# A Reproducible Synovial Fluid Lipidomic Signature of Infectious Arthritis

**DOI:** 10.64898/2026.12.30.26371760

**Authors:** Martina Kadlackova, Ales Kvasnicka, David Friedecky, Marketa Trajerova, Eva Kriegova, Radana Brumarova, Jin Gallo

**Affiliations:** Laboratory for Inherited Metabolic Disorders, Department of Medical Genetics, Faculty of Medicine and Dentistry, Palacký University and Department of Clinical Biochemistry, University Hospital Olomouc, Zdravotníků 248/7, 779 00 Olomouc, Czech Republic; Department of Medical Biochemistry, Oslo University Hospital, 4950 Sognsvannsveien 20, 0372 Oslo, Norway; Department of Immunology, Faculty of Medicine and Dentistry, Palacký University Olomouc and University Hospital Olomouc, Hněvotínská 3, 779 00 Olomouc, Czech Republic; Department of Orthopaedics, Faculty of Medicine and Dentistry, Palacký University Olomouc and University Hospital Olomouc, Zdravotníků 248/7, 779 00 Olomouc, Czech Republic

**Author notes:** corresponding authors: Prof. Jiří Gallo, MD, PhD; Zdravotníků 248/7, 779 00 Olomouc, Czech Republic; Radana Brumarová, PhD; Zdravotníků 248/7, 779 00 Olomouc, Czech Republic. authors contributed equally (Martina Kadlackova, Ales Kvasnicka).

**Keywords:** Osteoarthritis, infectious arthritis, periprosthetic joint infection, lipidomics, synovial fluid, biomarker

## Abstract

**Objective:** The accurate identification of infectious arthritis remains diagnostically challenging. This study evaluates whether synovial fluid (SF) lipidomic profiling can identify biomarkers associated with joint infection.

**Methods:** Targeted lipidomics of SF was performed by liquid chromatography–tandem mass spectrometry in two independent experiments comprising a total of 250 samples from patients with osteoarthritis (OA), native joint infection (INF), aseptic total joint revisions (TJR), and periprosthetic joint infections (PPI). In total, 378 lipid species across 20 lipid classes were statistically analysed using multivariate and univariate methods. A composite lipid score was generated using LASSO logistic regression.

**Results:** Infectious arthritis showed a reproducible lipidomic signature characterised by depletion of lysophospholipids and enrichment of ether-linked phospholipids and unsaturated triacylglycerols. Discriminant analysis differentiated INF from OA with high accuracy in both discovery and validation cohorts (0.93–1.00). A nine-lipid composite score achieved sensitivity of 0.90–1.00 and a specificity of 0.93–0.98. The composite lipid score was associated with neutrophil predominance in SF.

**Conclusion:** SF lipidomics demonstrated high discriminatory potential in distinguishing infectious and noninfectious arthritis. Altered ether-linked phospholipids and lysophospholipids represent reproducible candidate biomarkers with potential clinical utility in rapid pre-culture diagnostic decision-making.

## 1. INTRODUCTION

Native joint infection and periprosthetic infection (PPI) are serious conditions that can compromise joint function and patient health [1,2]. Their growing clinical burden underscores the need for timely diagnosis and appropriate treatment [3,4]. Synovial fluid (SF) analysis plays a central role in the diagnostic workup, providing information on the local inflammatory response and enabling microbiological investigation. Although numerous biochemical, immunological, microbiological, and physical approaches have been evaluated [5,6], distinguishing infection from noninfectious joint conditions often remains challenging, particularly in low-grade cases [7]. Host-related factors, infection dynamics, and variability in inflammatory responses can complicate the interpretation of diagnostic findings, while prior antibiotic exposure may reduce microbiological yield [8,9]. These limitations highlight the need for additional molecular markers that could complement existing diagnostic approaches. Lipids participate in inflammatory signalling, membrane remodelling, and host–pathogen interactions [10–13], providing a biological rationale for investigating SF lipid composition in joint infection. Lipidomic profiling may capture changes in the local joint environment that are not fully reflected by conventional inflammatory markers. However, alterations in lipid composition also occur in noninfectious joint disorders, and their diagnostic specificity for joint infection has not yet been established. A key question is therefore whether SF lipid profiles can reliably discriminate between infectious and noninfectious joint conditions.

Building on our previous studies of SF biomarkers in PPI [14–16], we compared SF lipid profiles across four patient groups: native joint infection (INF), knee osteoarthritis (OA), aseptic total joint revision (TJR), and PPI. We aimed to characterise infection-associated alterations in SF lipid composition and evaluate their discriminatory potential, particularly in distinguishing native joint infection from OA. This approach was intended to identify candidate lipid biomarkers for further validation as potential adjuncts to the diagnostic workup of joint infection.

## 2. MATERIALS AND METHODS

The analytical workflow (Figure 1) summarises the lipidomic study performed in two independent phases: a discovery study and a subsequent blinded validation experiment. Both phases followed the same analytical protocol, including SF collection, lipid extraction with internal standards, liquid chromatography coupled to tandem mass spectrometry (LC-MS/MS) analysis, and comprehensive statistical evaluation. The TJR and PPI groups were included only in the discovery phase to investigate whether similar lipidomic alterations were also present in samples from prosthetic joints. The validation experiment aimed to assess the reproducibility of the infection-associated lipidomic signature identified in the discovery phase by comparing INF and OA samples. During the validation phase, all samples were processed under blinded conditions, with clinical group assignments concealed during sample preparation, data acquisition, and initial data processing. Group assignments were disclosed only after completion of lipidomic data processing, prior to statistical evaluation of the classification models.

**Figure 1.**
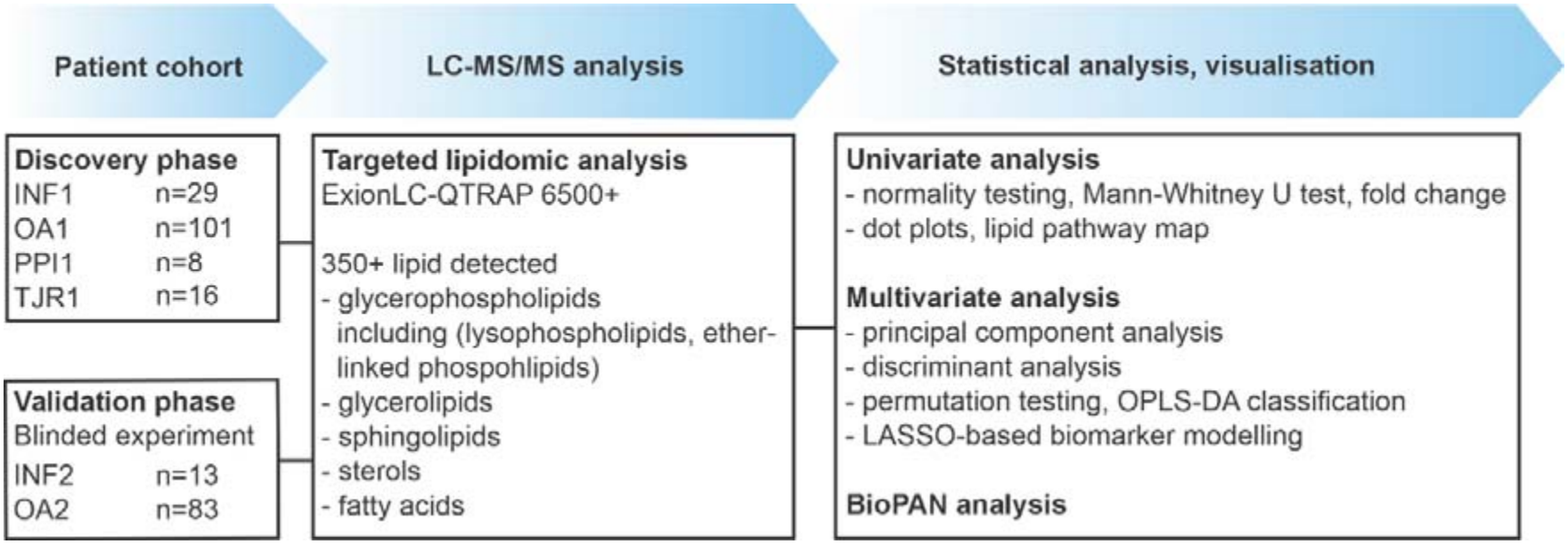
Schematic overview of the lipidomic workflow applied in the discovery and validation phases. The discovery phase (phase 1) included patients with native joint infection (INF), osteoarthritis (OA), periprosthetic joint infection (PPI), and aseptic total joint revision (TJR). The validation phase (phase 2) comprised INF and OA samples. Synovial fluid was analysed using targeted liquid chromatography–tandem mass spectrometry (LC–MS/MS), followed by univariate and multivariate statistical analyses, LASSO-based biomarker modelling, and BioPAN pathway analysis.

### 2.1. Chemicals and reagents

Acetonitrile (MeCN), isopropanol (IPA), water, formic acid, and ammonium formate (all LC/MS grade) were purchased from Sigma-Aldrich (St. Louis, MO, USA). SPLASH® LIPIDOMIX® Mass Spec Standard mixture and ceramide (d18:1-d7/15:0) were purchased from Avanti Polar Lipids (Alabaster, AL, USA).

### 2.2. Patient groups

The study included 250 patients (male/female: 163/87; median age 62 years) recruited at the Department of Orthopaedics, University Hospital Olomouc, Czech Republic. Written informed consent was obtained from all participants, and the study protocol was approved by the institutional Ethics Committee (ID: NW24-10-00395). All procedures conformed to the Declaration of Helsinki. Patients were classified into four clinically relevant categories spanning the infectious–noninfectious spectrum of joint pathology:

OA – knee osteoarthritis with synovial effusion and radiographic and clinical signs of OA, but without clinical, cytological, or microbiological signs of infection [17].

INF – native knee joint infections (septic arthritis), classified according to currently accepted diagnostic criteria [2,18].

TJR – samples obtained from aseptic total joint revisions without evidence of infection, serving as noninfectious prosthetic controls.

PPI – periprosthetic joint infections defined according to contemporary consensus criteria integrating clinical presentation, SF cytology, inflammatory biomarkers, microbiology, and histopathology [19].

Detailed demographic and clinical characteristics are summarised in Table 1.

**Table 1.** Clinical characteristics of the discovery (phase 1) and validation (phase 2) patient cohorts.

| Parameter | **OA1 (n=101)** | **INF1 (n=29)** | **PPI1 (n=8)** | **TJR1 (n=16)** | **OA2 (n=83)** | **INF2 (n=13)** |
|---|---|---|---|---|---|---|
| Sex (male/female) | 65/36 | 18/11 | 4/4 | 13/3 | 52/31 | 11/2 |
| Age at SF sampling (years) | 64.7 ± 2.3; [39.0–96.0]; 0 | 62.3 ± 4.0; [45.0–78.0]; 0 | 68.4 ± 5.6; [56.0–75.0]; 0 | 69.8 ± 5.4; [56.0–94.0]; 0 | 61.8 ± 2.6; [33.0–88.0]; 0 | 52.5 ± 9.9; [14.0–74.0]; 0 |
| BMI (kg/m<sup>2</sup>) | 31.3 ± 1.2; [17.0–44.4]; 53 | 27.4 ± 2.4; [22.2–33.8]; 17 | 32.5 ± 5.4; [26.2–38.9]; 2 | 31.6 ± 5.2; [27.7–40.9]; 10 | 30.1 ± 1.3; [19.2–50.2]; 19 | 24.9 ± 3.7; [17.6–30.3]; 6 |
| SF volume (mL) | 14.3 ± 1.7; [3.0–48.0]; 1 | 17.2 ± 3.7; [3.5–41.0]; 0 | 13.7 ± 9.9; [4.0–39.0]; 0 | 19.6 ± 5.9; [6.0–37.0]; 0 | 15.9 ± 2.4; [3.0–60.0]; 0 | 18.1 ± 7.7; [9.0–56.0]; 0 |
| Absolute CD45⁺ immune cell count in SF (×10□/L) | 0.4 ± 0.2; [0.0–10.7]; 4 | 18.29 ± 6.52; [0.21–70.43]; 0 | 36.3 ± 45.4; [0.1–149.1]; 0 | 0.3 ± 0.2; [0.0–1.7]; 0 | 0.2 ± 0.04; [0.0–0.9]; 0 | 26.5 ± 7.4; [10.4–50.9]; 0 |
| Lymphocytes (%) | 39.6 ± 3.8; [3.5–88.5]; 0 | 6.18 ± 1.68; [0.8–16.1]; 0 | 15.7 ± 16.9; [0.7–60.2]; 0 | 44.3 ± 10.2; [13.3–80.9]; 0 | 37.2 ± 3.8; [5.3–81.9]; 0 | 6.7 ± 4.5; [0.3–23.0]; 0 |
| Monocyte-macrophage lineage cells (%) | 48.1 ± 3.9; [7.2–91.4]; 0 | 9.8 ± 3.3; [1.4–35.5]; 0 | 13.61 ± 8.80; [3.11–34.60]; 0 | 36.0 ± 10.2; [7.5–69.3]; 0 | 47.1 ± 4.2; [7.6–91.3]; 0 | 5.8 ± 2.5; [1.4–14.9]; 0 |
| Neutrophils (%) | 11.2 ± 2.0; [0.5–51.6]; 0 | 83.3 ± 3.8; [54.7–96.0]; 0 | 69.3 ± 23.8; [3.4–95.4]; 0 | 18.0 ± 7.0; [4.4–40.8]; 0 | 13.6 ± 2.3; [0.5–49.9]; 0 | 86.6 ± 4.6; [73.3–96.0]; 0 |
| NK cells (% of singlets) | 4.31 ± 0.66; [0.23–16.30]; 0 | 0.36 ± 0.15; [0.03–1.71]; 0 | 1.09 ± 0.87; [0.19–3.35]; 0 | 3.12 ± 1.42; [0.95–10.10]; 0 | 2.86 ± 0.52; [0.12–10.70]; 0 | 0.26 ± 0.10; [0.05–0.53]; 0 |
| NK cells (% of lymphocytes) | 11.2 ± 1.4; [1.1–40.2]; 0 | 7.0 ± 2.1; [1.3–25.3]; 0 | 15.0 ± 9.4; [2.8–38.6]; 0 | 7.0 ± 2.6; [2.4–20.9]; 0 | 7.9 ± 1.2; [0.7–25.4]; 0 | 8.8 ± 5.9; [1.0–39.1]; 0 |
| NK cells – absolute count (cells/µL) | 20.14 ± 17.20; [0.20–872.92]; 0 | 42.50 ± 16.12; [1.80–199.23]; 0 | 121.54 ± 120.13; [3.17–402.58]; 0 | 8.97 ± 7.01; [0.80–43.05]; 0 | 6.36 ± 2.95; [0.06–100.79]; 0 | 69.09 ± 36.84; [7.51–213.70]; 0 |
| Th cells (% of CD3+ T cells) | 43.5 ± 2.7; [17.1–75.3]; 0 | 65.6 ± 6.7; [25.1–96.0]; 0 | 56.5 ± 15.3; [28.6–75.9]; 0 | 52.9 ± 5.5; [30.7–72.7]; 0 | 44.5 ± 2.8; [20.0–81.6]; 0 | 69.9 ± 6.0; [55.0–85.8]; 1 |
| Tregs (% of singlets) | 0.74 ± 0.13; [0.04–3.35]; 0 | 0.35 ± 0.23; [0.00–2.90]; 0 | 0.33 ± 0.24; [0.02–0.75]; 0 | 0.84 ± 0.45; [0.07–3.44]; 0 | 0.61 ± 0.13; [0.05–2.25]; 17 | 0.23 ± 0.18; [0.00–0.76]; 0 |
| Tregs (% of lymphocytes) | 2.0 ± 0.3; [0.3–6.4]; 0 | 4.2 ± 1.6; [0.2–18.0]; 0 | 3.8 ± 2.7; [1.2–11.4]; 0 | 1.7 ± 0.7; [0.2–5.5]; 0 | 1.7 ± 0.3; [0.2–5.0]; 17 | 3.4 ± 2.3; [0.0–13.3]; 0 |

Data are presented as mean ± 95% confidence interval (CI); [minimum–maximum]; number of missing values. SF, synovial fluid; INF, native joint infection; OA, knee osteoarthritis; TJR, aseptic total joint revision; PPI, periprosthetic joint infection.

### 2.3. Sample collection and handling

SF samples were obtained intraoperatively from all patient groups: in OA patients during total knee arthroplasty, in TJR and PPI patients during revision procedures, and in INF patients during open or arthroscopic surgery. Samples from the validation cohort were collected and processed using the same standardised procedures. In all groups, aspiration was performed prior to arthrotomy and without any lavage, under aseptic conditions to minimise contamination. Samples were immediately processed by centrifugation (2,000 × g, 10 min, 4 °C). Supernatants were aliquoted, frozen, and stored at −80 °C until lipidomic analysis. No freeze–thaw cycles were permitted prior to sample preparation.

### 2.4. Sample preparation for lipidomic analysis

Lipids were extracted according to a previously optimised IPA-based protocol adapted from published methods [20,21]. Briefly, SF (20 µL) was mixed with 60 µL of IPA containing internal standards (Supplementary Table 1), incubated at −20 °C for protein precipitation, and centrifuged (14,000 × g, 10 min, 4 °C). An aliquot of each sample (10 µL) was collected for the preparation of the pooled quality control (QC) sample.

### 2.5. Targeted lipidomic analysis

The discovery and validation cohorts were analysed in two separate analytical batches several months apart. Targeted lipidomics was performed using LC–MS/MS on an ExionLC system coupled to a QTRAP® 6500+ mass spectrometer (Sciex, USA). Lipid species were separated on a CSH C18 column (100 × 2.1 mm, 1.7 µm, 130 Å) equipped with a VanGuard Acquity UPLC CSH C18 pre-column (5 × 2.1 mm, 1.7 µm, 130 Å). Data acquisition was performed in scheduled multiple reaction monitoring (MRM) mode using simultaneous positive and negative ionisation. The method combined a pseudo-targeted lipidomic approach for assessment of lipids present in pooled QC samples with subsequent targeted analysis performed under identical LC–MS/MS conditions [22]. Lipid annotation was assessed using lipid elution pattern as described previously [13] and shown in Supplementary Figure 1. Additional methodological details are provided in the Supplementary Methods and Supplementary Table 2.

### 2.6. Data treatment and statistical analysis

The statistical power of the study was evaluated using TIBCO Statistica (v14, Palo Alto, CA, USA). An effect size >0.595 (Cohen’s d) was calculated as statistically significant for the comparison of 29 and 101 samples in the discovery experiment, based on a two-tailed t-test under conditions of type I error (α = 0.05) and required power (1-β = 0.8).

Data from the lipidomic analysis were processed using SCIEX OS software (Sciex, version 1.6.1). The discovery and validation datasets were processed separately using identical procedures. To minimise analytical variability, peak areas were normalised to the corresponding internal standards (one internal standard per lipid (sub)class; Supplementary Table 1) within each analytical batch. Instrumental signal drift was corrected using locally estimated scatterplot smoothing (LOESS) based on pooled QC. Lipid concentrations calculated using this approach [13] are considered semiquantitative (Level 3) according to the Lipidomics Standards Initiative guidelines [23] and are summarised in Supplementary Table 3. Prior to statistical analysis, data were natural log-transformed, mean-centred and Pareto-scaled. Statistical analyses were performed using GraphPad (version 10.0, San Diego, California, USA), SIMCA (version 15.0, Umetrics, Umeå, Sweden), and R (version 4.5.1) with the Metabol package [24]. Both multivariate (principal component analysis, PCA; orthogonal partial least squares discriminant analysis, OPLS-DA) and univariate (Mann–Whitney U test, Kruskal–Wallis test, fold change analysis) approaches were applied (Figures 2, 3; Supplementary Figures 2, 4, 5; Supplementary Table 4). The robustness of the OPLS-DA model was evaluated by permutation testing (n = 999) to examine potential overfitting (Supplementary Figure 3). Model training was performed using all detected lipids from the OA1 and INF1 groups (Figure 2C), and the trained model was subsequently applied to the entire dataset. For global visualisation of lipid alterations, Cytoscape [25] was used to construct pathway-based representations (Figure 3A; Supplementary Figure 4), where each detected lipid was displayed as a node. Node size corresponded to -log10(p-value), while node colour reflected log2(fold change), with red and blue indicating increased and decreased abundance, respectively. To complement the network-level visualisation, representative species from the most discriminative lipid classes were examined using dot plots (Figure 3B; Supplementary Figure 5). Group differences were assessed by the Kruskal–Wallis test followed by Dunn’s multiple comparisons test, and multiplicity-adjusted p-values are reported for significant comparisons with the OA1 group. To explore structural patterns within lipid classes, lipid species were mapped according to total acyl chain length and degree of unsaturation (Figure 3C; Supplementary Figure 6). Statistical significance, expressed as -log10(p-value), was encoded by node size, and the direction of change, expressed as log2(fold change), by colour intensity. To visualise lipid remodelling at the pathway level, we applied BioPAN [26] (Supplementary Figures 7, 8). Lipid profiles from INF1 and OA1 were compared to evaluate directionally consistent substrate–product transitions across annotated lipid metabolic pathways. To evaluate the combined diagnostic potential of selected lipid biomarkers, LASSO (least absolute shrinkage and selection operator)-regularised logistic regression was applied as an independent multivariate approach (Figure 4) [27]. The analysis was performed in Python (version 3.14.2) using the scikit-learn library (LogisticRegressionCV) [28]. Model training and hyperparameter selection were restricted to the discovery experiment, with the regularisation parameter selected by 5-fold cross-validation optimising the area under the receiver operating characteristic curve. The final model was refitted on the full discovery dataset and applied unchanged to the validation experiment. The LASSO-derived score was defined as the linear predictor (decision function) of the fitted model. Percentile-based thresholds (90th, 95th, 97.5th and 99th) were derived exclusively from the score distribution of OA samples in the discovery experiment and subsequently applied to both experiments. Diagnostic performance was assessed using sensitivity, specificity, and positive and negative likelihood ratios (LR+ and LR-). In addition to dichotomous thresholds, interval-specific likelihood ratios were calculated for score intervals bounded by the percentile thresholds. For visualisation of the relationship between the LASSO-derived score and neutrophil percentage in SF, a signed logarithmic scale was used to preserve score directionality.

**Figure 2.**
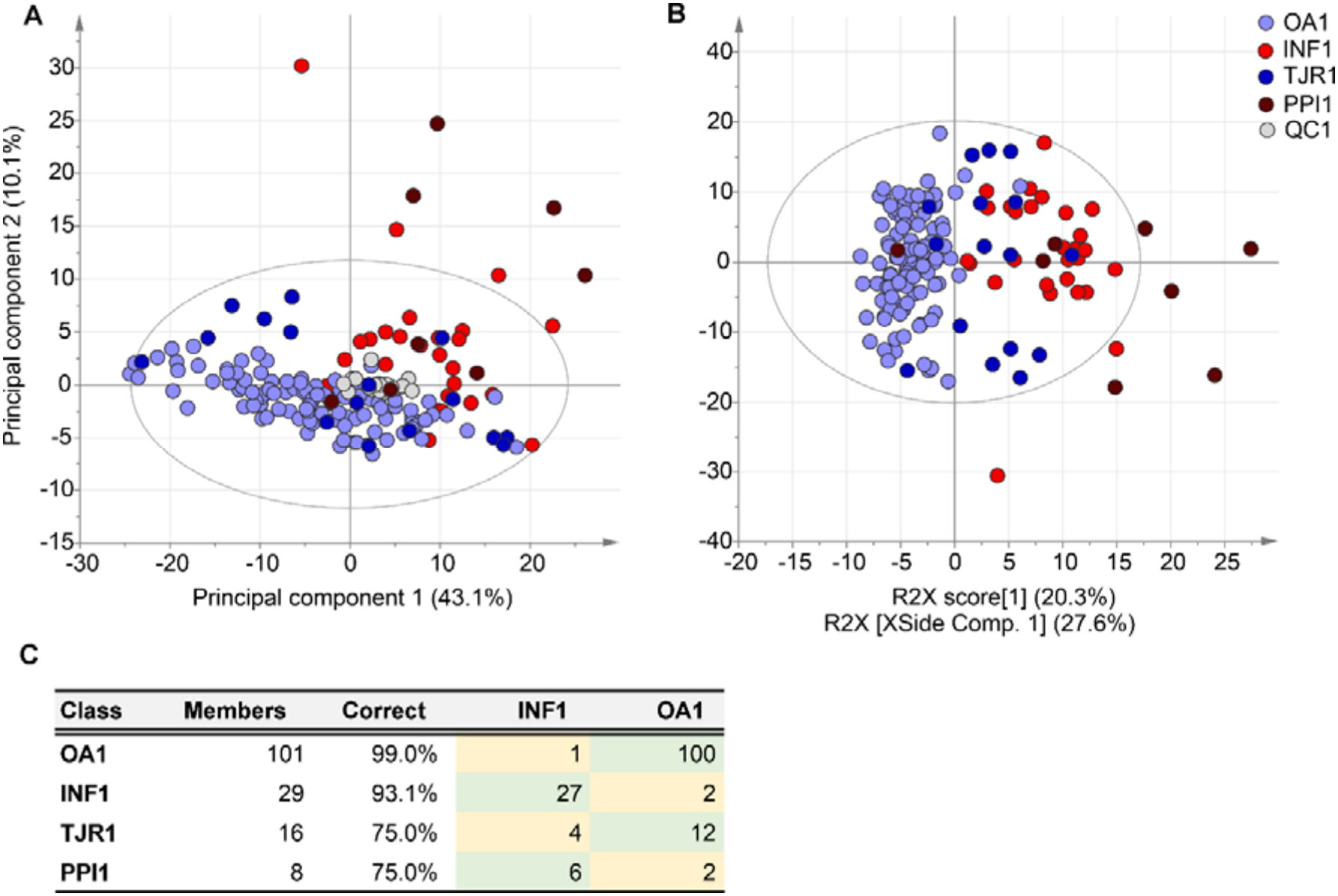
Multivariate statistical analysis of lipidomic data from the discovery cohort. (A) Unsupervised principal component analysis (PCA) and (B) supervised orthogonal partial least squares discriminant analysis (OPLS-DA) showing partial separation between infectious (INF1, PPI1) and noninfectious (OA1, TJR1) samples. (C) OPLS-DA classification results summarising model performance across subgroups, with classification accuracy ranging from 75% to 99% across individual groups (OA1, INF1, TJR1, and PPI1).

**Figure 3.**
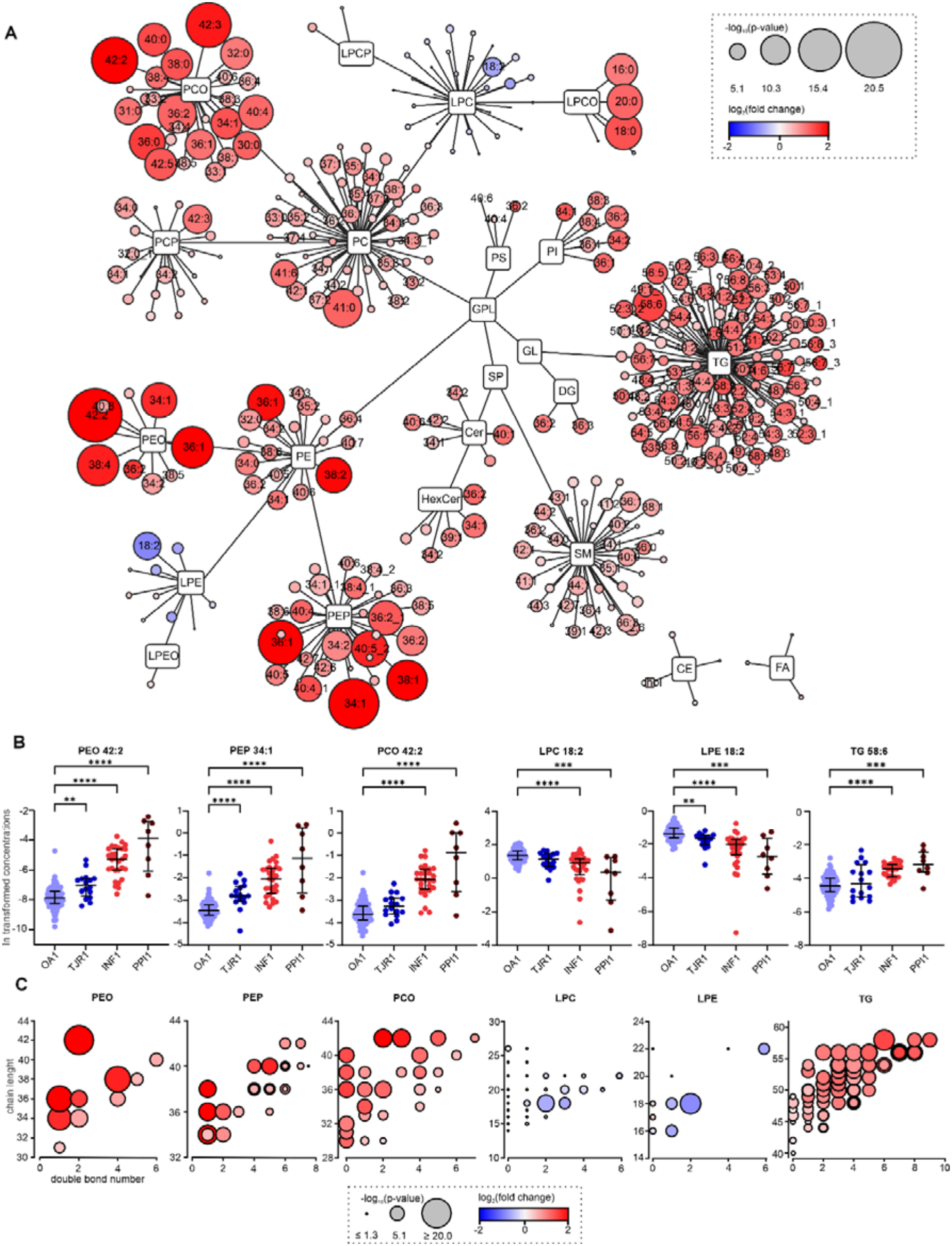
Ether-linked phospholipid enrichment and lysophospholipid depletion define the lipidomic signature of infectious arthritis in synovial fluid. A) Lipid network map visualising alterations between INF1 and OA1 groups. Node size corresponds to –log10(p-value) and colour indicates log₂(fold change), where red indicates increased and blue decreased abundance in INF1. Ether-linked phospholipid classes (PE P-, PE O-, PC O-) show the strongest increases in infection, whereas lysophospholipids (LPC, LPE), especially 18:2-containing species, are decreased. Lipid species showing statistically significant differences according to the Mann–Whitney U test with Bonferroni correction are labelled by name. B) Representative lipid species from the most discriminative lipid classes, illustrating differences in lipid abundance across diagnostic groups (OA1, INF1, TJR1, and PPI1). Statistical differences were assessed using the Kruskal–Wallis test followed by Dunn’s multiple comparisons test. Adjusted p-values are shown for significant comparisons relative to OA1 (**p < 0.01, ***p < 0.001, ****p < 0.0001). C) Lipid class–specific distribution of altered lipid species plotted according to fatty-acyl chain length and double-bond number. Node size represents -log_10_(p-value), and colour indicates logD(fold change) (red = increased in INF1; blue = decreased). Several TG species with higher degrees of unsaturation show increased abundance in INF1 samples. Abbreviations: ceramides (Cer), hexosylceramides (HexCer), glycerolipids (GL), glycerophospholipids (GPL), cholesterol (Chol), lysophosphatidylcholines (LPC), lysophosphatidylcholine plasmalogens/plasmanyls (LPC P-/O-), phosphatidylcholines (PC), phosphatidylcholine plasmalogens/plasmanyls (PC P-/O-), lysophosphatidylethanolamines (LPE), lysophosphatidylethanolamine plasmanyls (LPE O-), phosphatidylethanolamines (PE), phosphatidylethanolamine plasmalogens/plasmanyls (PE P-/O-), phosphatidylinositols (PI), phosphatidylserines (PS), sphingomyelins (SM), sphingolipids (SP), diacylglycerols (DG), triacylglycerols (TG), cholesteryl esters (CE) and free fatty acids (FA).

**Figure 4.**
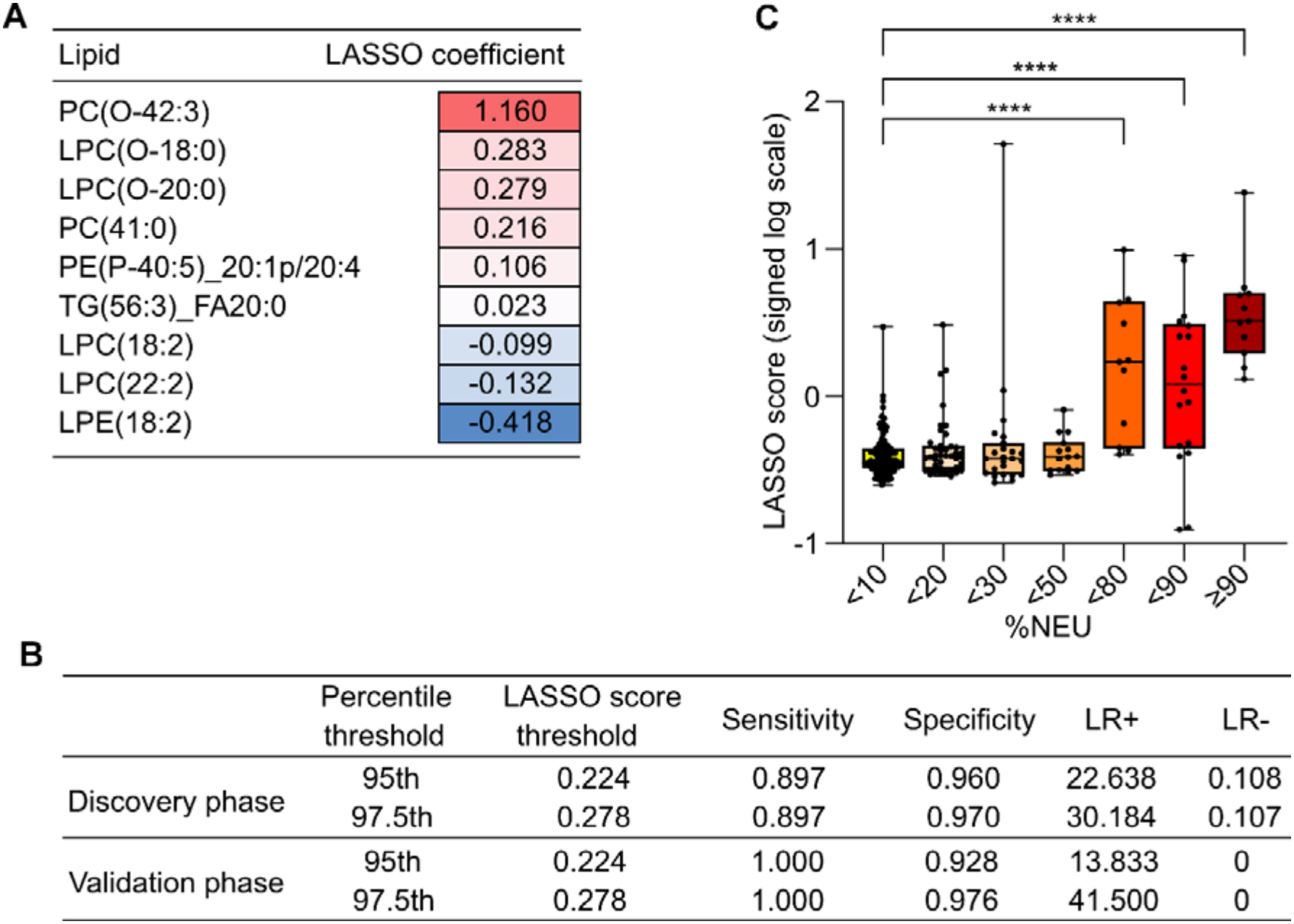
LASSO-based evaluation of combined lipid biomarkers. A) LASSO-derived composite lipid biomarker score integrating nine lipid species. B) Likelihood ratio–based diagnostic performance of the lipid score in discovery and validation experiments, showing consistent discriminatory performance across both cohorts. C) Relationship between the LASSO-derived score and neutrophil percentage in synovial fluid; group differences were assessed using the Kruskal-Wallis test with Dunn’s correction. Signed logarithmic scaling was used to visualise both positive and negative score values. Multiplicity-adjusted p-values are reported only for groups exhibiting statistically significant differences relative to %NEU <10 (****p < 0.0001).

Finally, we investigated the influence of demographic and clinical characteristics on lipidomic profiles. The effects of sex, age (≤60 vs. >60 years), and BMI (<30 vs. ≥30 kg/m^2^) were explored using PCA score plots stratified by these characteristics. Additional PCA analyses were performed after separate adjustment for each variable using lipid-wise ordinary least squares regression models that included diagnostic group as a categorical covariate (Supplementary Figure 9). Differences in individual lipid abundances between the corresponding subgroups were assessed within each diagnostic group using the Mann–Whitney U test with Bonferroni correction for multiple testing (Supplementary Figure 10).

## 3. RESULTS

### 3.1. Complex lipid alterations associated with infectious arthritis

Targeted lipidomic profiling of SF detected 378 lipids, representing all major lipid classes, including glycerophospholipids, glycerolipids, sphingolipids, sterols, and free fatty acids.

Unsupervised PCA performed in the discovery phase demonstrated partial separation between infected joint samples (INF1 and PPI1) and noninfected osteoarthritis groups (OA1 and TJR1), explaining 53.2% of the total variance (PC1: 43.1%, PC2: 10.1%) (Figure 2A). Samples obtained by standard SF aspiration and those collected intraoperatively during TJR largely overlapped within their respective diagnostic groups, indicating that the sample collection method did not substantially influence lipidomic profiles. Tight clustering of QC samples confirmed analytical reproducibility. Supervised OPLS-DA further improved separation of OA from INF samples (Figure 2B). Permutation testing (nD=D999) confirmed the reliability of the OPLS-DA model, demonstrating statistically significant performance characterised by high explained variance (R²Y = 0.839) and strong predictive ability (Q² = 0.651) in discriminating between INF1 and OA1 samples (Supplementary Figure 3). OPLS-DA classification achieved high accuracy for OA1 (99.0%) and INF1 (93.1%), with minimal misclassification (Figure 2C). Lower classification accuracy was observed for samples obtained during total joint revisions, with TJR1 and PPI1 samples classified with 75.0% accuracy. To visualise lipidomic alterations, a lipid class–based network analysis was generated (Figure 3A), grouping all detected lipid species according to their biochemical classes. The most pronounced changes were observed among ether- and vinyl ether-linked phospholipids, particularly PE P-/O- and PC O- species, which were elevated in infected SF samples. In contrast, downregulation was largely restricted to lysophospholipid classes, specifically LPE 18:2 and LPC 18:2 (Figure 3A). Notably, these phospholipid species tended to exhibit stronger effect sizes in PPI1 samples (Figure 3B). In addition, unsaturated TG showed increased abundance in infected samples, particularly species with higher degrees of acyl-chain unsaturation (Figure 3C). Other lipid classes, including sphingomyelins and ceramides, displayed variable but generally elevated levels, whereas cholesteryl esters and free fatty acids remained largely unchanged (Figure 3A).

### 3.2. Pathway-oriented analysis of lipid remodelling

To assess whether lipidomic alterations were consistent with phospholipid remodelling pathways, we performed a pathway-oriented analysis using BioPAN (Supplementary Figures 7, 8). The results indicated a coordinated shift from lysophospholipids towards diacyl phospholipids, with dominant transitions involving LPC→PC and LPE→PE. In addition, ether-linked phospholipid classes showed consistent enrichment. These patterns were concordant with the lipid class distributions, molecular species–level changes, and multivariate structures observed in both experiments. A complete list of altered lipid reaction chains, including corresponding z-scores and predicted genes, is provided in Supplementary Table 5 and Supplementary Figure 8.

### 3.3. Cross-experiment validation demonstrates stability of infection-associated lipidomic remodelling

To validate the reproducibility of the lipidomic signature identified in the discovery phase, we performed an independent experiment using a newly collected cohort of SF samples analysed under identical conditions. Multivariate analyses confirmed a high degree of concordance between the discovery and validation datasets. Unsupervised PCA (Supplementary Figure 2A) revealed a comparable global data structure, with partial separation between infectious and noninfectious samples and similar variance explained by the first principal component (44.0%). OPLS-DA reproduced the discrimination observed in the discovery phase, with comparable score plot geometry and class separation patterns (Supplementary Figure 2B). Subsequently, the OPLS-DA model trained on the discovery cohort was applied to the independent validation dataset, yielding classification accuracies of 1.00 (13/13) for INF2 samples and 0.98 (81/83) for OA2 samples, underscoring the robustness of the identified lipidomic signature. These findings were further supported by pathway-level visualisation using Cytoscape lipid maps, which revealed highly similar network topologies and directionality of changes across lipid classes (Supplementary Figure 4A). In particular, ether- and vinyl ether-linked phospholipids (PE O-/P- and PC O- species) were consistently elevated in INF2, whereas lysophospholipids were reproducibly decreased. At the univariate level, the most discriminative lipids identified during discovery exhibited comparable effect sizes and directionality in the validation experiment, as illustrated by dot plots and confirmed by statistical testing (Supplementary Figure 5). Together, the concordant PCA and OPLS-DA patterns, consistent lipid network maps, and reproducible changes in key lipid species support the robustness of the identified INF-associated lipidomic signature across independent sample sets.

To further assess the influence of patient characteristics on lipidomic profiles, unadjusted PCA score plots were examined according to sex, age, and BMI, and PCA was repeated after separate adjustment for these variables. No distinct clustering associated with these characteristics was observed, and the overall distribution of diagnostic groups remained largely unchanged after adjustment (Supplementary Figure 9). Nevertheless, sex-stratified analysis revealed reproducible differences in SM composition within the OA cohorts, with significantly higher abundances of SM(31:1), SM(31:2), SM(32:2), and SM(33:2) in female than in male patients in both experiments (Bonferroni-adjusted p < 0.05; Supplementary Figure 10). No significant sex-associated lipid differences were detected in the other diagnostic groups after correction for multiple testing.

### 3.4. A LASSO-based composite lipid score discriminates between infectious arthritis and osteoarthritis

To translate lipidomic alterations into a clinically applicable diagnostic tool, we applied LASSO-regularised logistic regression to derive a compact composite lipid score integrating nine lipid species (Figure 4A). LASSO was selected to prioritise model parsimony and interpretability, facilitating biological transparency and potential clinical translation. Model training and threshold selection were restricted to the discovery experiment, and all parameters were applied unchanged to the validation dataset. In the discovery experiment, the composite score demonstrated strong discriminatory performance (Figure 4B). At the 95th percentile threshold, sensitivity and specificity reached 0.90 and 0.96, corresponding to a positive likelihood ratio (LR+) of 22.6 and a negative likelihood ratio (LR-) of 0.11. Likelihood ratios quantify the extent to which a test result modifies disease probability; LR+ values >10 and LR- values <0.1 are generally considered strong evidence for ruling in or ruling out disease. Increasing the threshold to the 97.5th percentile further improved specificity (0.97) while maintaining sensitivity, resulting in an LR+ of 30.2 with an unchanged LR-. Diagnostic performance was confirmed in the independent validation experiment (Figure 4B). Sensitivity remained 1.00 at both percentile thresholds, with specificities of 0.93 and 0.98 at the 95th and 97.5th percentiles, yielding LR+ values of 13.8 and 41.5, respectively. No false-negative cases were observed in the validation experiment (LR-= 0). Additional percentile thresholds (90th and 99th percentiles) and interval-specific likelihood ratios are provided in Supplementary Table 6. Across the full set of OA and INF samples, the LASSO-derived score increased progressively with higher neutrophil percentages in SF (Figure 4C). Differences across neutrophil percentage categories were statistically significant (Kruskal-Wallis test with Dunn’s post hoc correction).

## 4. DISCUSSION

This study identified a reproducible SF lipidomic signature associated with joint infection, characterised by depletion of selected lysophospholipids alongside enrichment of ether-linked phospholipids and unsaturated TG species. A nine-lipid composite score derived from the discovery phase was subsequently applied to a separate validation cohort using the predefined model and classification thresholds. The score correctly classified all 13 patients with INF and 81 of 83 patients with OA, demonstrating its discriminatory potential within the studied population. These findings provide a basis for investigating SF lipidomics as a complementary diagnostic approach to joint infection while offering insights into infection-associated changes in lipid metabolism within the joint microenvironment.

### 4.1. Biological interpretation of the lipidomic signature

The lipidomic alterations observed in infected joints are consistent with infection-associated remodelling of host lipid metabolism, potentially involving oxidative stress [11,12,29]. Activated neutrophils and macrophages generate reactive oxygen species (ROS), which contribute to oxidative damage of membrane phospholipids and subsequent membrane remodelling [30,31]. In line with this biological context, our analysis revealed marked alterations in major phospholipid classes, including increased abundances of ether-linked and diacyl PC/PE species, accompanied by decreased levels of selected lysophospholipids, in infectious groups compared to noninfectious samples (Figure 3). Ether-linked phospholipids are important components of cellular membranes and have been implicated in cellular responses to ROS; therefore, their increased abundance in SF samples from patients with infectious arthritis may reflect an adaptive response to infection-associated oxidative stress (Figure 5) [32,33]. The Lands cycle represents an important pathway of phospholipid remodelling, in which phospholipids are hydrolysed by phospholipase A2 (PLA2) and subsequently reacylated by lysophospholipid acyltransferases, thereby reshaping membrane composition [34–36]. PLA2-mediated hydrolysis releases fatty acids, including polyunsaturated fatty acids (PUFA), which serve as precursors of inflammatory lipid mediators, including prostaglandins and leukotrienes [37,38]. In addition to phospholipid remodelling, the accumulation of unsaturated TG in lipid droplets may represent another protective mechanism that helps cells cope with infection-associated oxidative stress. Lipid droplets act as reservoirs that store excess fatty acids, particularly PUFA, in the form of neutral lipids such as TG, thereby limiting their incorporation into membranes where they would be highly susceptible to peroxidation [39,40]. In inflammatory environments, lipid droplets may also provide a regulated source of fatty acids, supporting membrane phospholipid remodelling and the production of bioactive lipid mediators [38,40]. In line with these mechanisms, the increased abundance of several unsaturated TG species in INF samples may reflect cellular adaptation to infection-associated oxidative stress. Although the present study cannot directly determine the origin of individual lipid species, the observed lipidomic changes may reflect infection-associated remodelling of host lipid metabolism. This interpretation is supported by similar lipidomic alterations previously described in systemic infection and sepsis [12,38]. Bacterial lipids may also contribute to the SF lipid profile. However, bacterial membranes commonly contain phospholipids such as PG, CL, and, depending on the species, PE, whereas PC is less widespread [41,42]. These differences, together with the observed changes across multiple lipid classes, suggest that the lipidomic alterations may reflect a broader host response and may not be fully explained by contributions from bacterial membranes alone.

**Figure 5.**
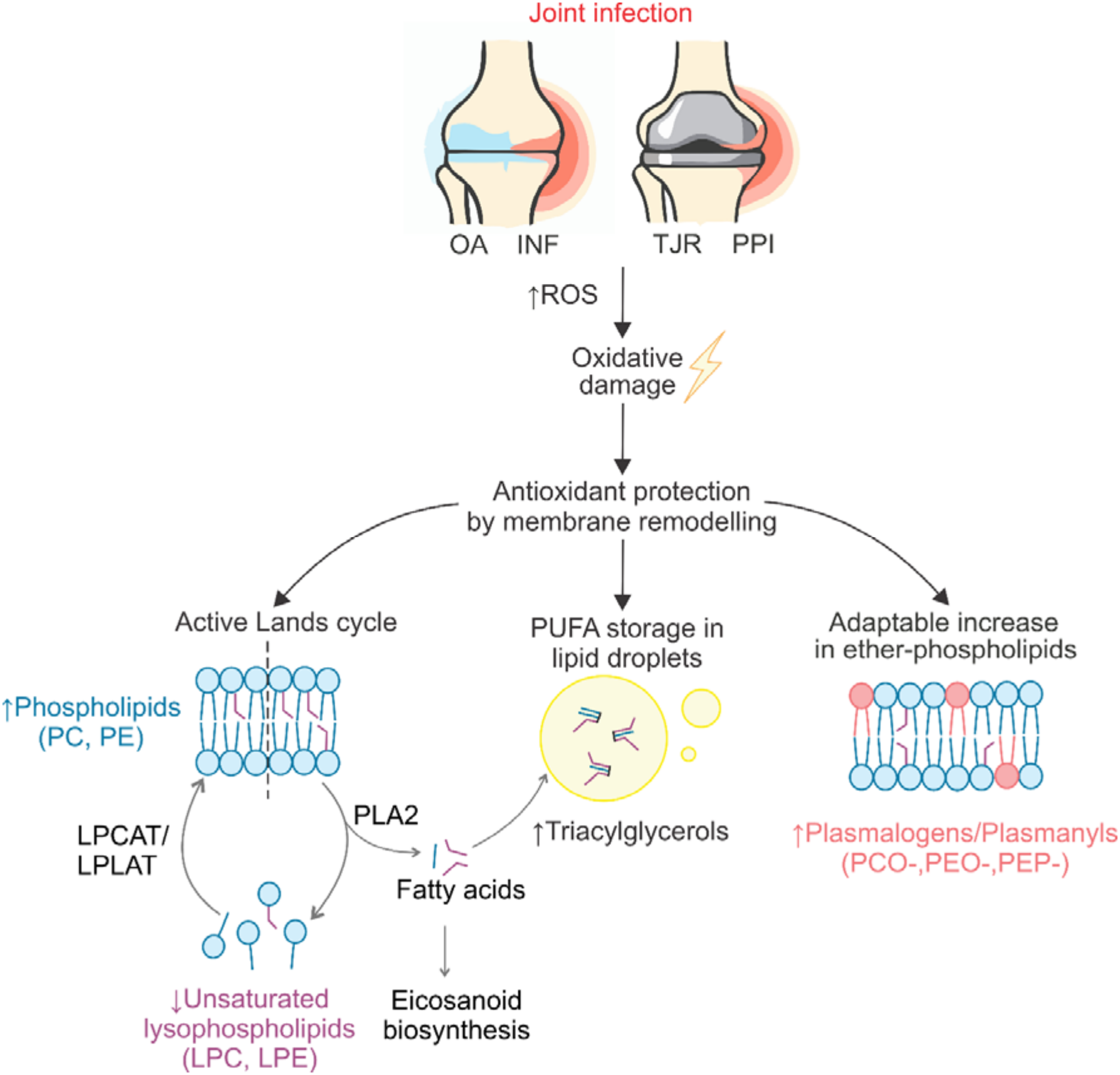
Proposed mechanism of infection-associated lipid remodelling in the joint microenvironment. Joint infection is associated with increased oxidative stress, leading to oxidative damage of membrane phospholipids. This may trigger phospholipid remodelling through the Lands cycle and contribute to the observed enrichment of ether-linked phospholipids. Polyunsaturated fatty acids released from membrane phospholipids may serve as substrates for the synthesis of inflammatory lipid mediators such as eicosanoids, or alternatively be sequestered in lipid droplets as triacylglycerols, thereby protecting membrane lipids from peroxidation. PLA2 -phospholipase AD; LPLAT - lysophospholipid acyltransferase; LPCAT - lysophosphatidylcholine acyltransferase.

### 4.2. Diagnostic performance and scope of validation

A major strength of this study was the application of a discovery-derived score and unchanged thresholds to a separate validation cohort. The nine-lipid LASSO score translated this biological pattern into a compact, clinically applicable tool. Trained exclusively on the discovery cohort and applied unchanged to an independent blinded validation dataset, it achieved a sensitivity of 1.00 with no false-negative cases (13/13; 95% CI, 0.753–1.00) and a specificity of 0.93–0.98, yielding positive likelihood ratios of up to 41.5. However, the absence of false-negative results in a small validation cohort should be interpreted cautiously, given the limited number of infected patients. The resulting uncertainty in sensitivity estimates and the potential influence of patient selection and disease spectrum emphasise the need for larger, clinically representative validation cohorts [43,44]. The corresponding LR– of 0 is a sample estimate that also requires confirmation in larger populations.

The relationship with neutrophil predominance provides biological context but leaves the incremental diagnostic contribution of lipidomics unresolved. A formal comparison of standard diagnostic markers with and without the lipid score is needed to determine whether the additional measurements improve diagnostic assessment. An additional finding was the reproducible association between sex and SM composition in SF in both OA cohorts, with female patients exhibiting higher abundances of several SM species. To our knowledge, this is the first report of reproducible sex-associated differences in individual SM species in OA synovial fluid, extending previous observations of sex-related variation in circulating SM [45]. Notably, none of these SM species were included in the nine-lipid LASSO-derived diagnostic score, and adjustment for sex did not substantially alter the overall separation of diagnostic groups. This suggests that the observed sex-associated differences were unlikely to be major determinants of diagnostic performance.

### 4.3. Implications

If validated in clinically representative populations, a targeted lipid panel could serve as an adjunct to established diagnostic pathways. Threshold-specific or interval-specific likelihood ratios could support the updating of infection probability, provided that their performance is confirmed in the intended clinical setting. The assay would not replace microbiological investigation, which remains necessary for pathogen identification and treatment selection. Patients with discordant routine findings, prior antibiotic exposure, or suspected low-grade infection are relevant populations for future evaluation. The present results do not yet establish diagnostic benefit in these settings. Their inclusion in prospective studies will be important for determining whether lipidomics addresses a clinically meaningful gap rather than reproducing information already captured by conventional inflammatory markers. The use of a 20-µL SF sample and the reduction of the signature to nine lipids provide a practical starting point for assay development. Transfer to a dedicated targeted LC–MS/MS panel would nevertheless require confirmation of analyte identity and selectivity, suitable calibration and internal standards, and assessment of precision, matrix effects, stability, and inter-laboratory reproducibility. Any change in analytical platform or quantification procedure would also require verification that the original model and thresholds remain applicable. Turnaround time, cost, and compatibility with clinical workflows must be evaluated before routine implementation.

### 4.4. Strengths, limitations and future directions

A methodological strength of this study was the use of contemporary diagnostic criteria. Culture-negative cases meeting the applicable diagnostic criteria were therefore included in the infected group, thereby better reflecting the clinical spectrum of joint infection. Nevertheless, some uncertainty in reference-standard classification remains possible even when established diagnostic criteria are applied. This single-centre study included small prosthetic-joint subgroups, particularly PPI (n = 8) and TJR (n = 16), limiting the precision and scope of subgroup conclusions. The use of OA and selected aseptic revision cases as comparators may also overestimate specificity relative to a population undergoing evaluation for suspected infection. Noninfectious mimickers, including crystal arthropathy, inflammatory arthritis, metallosis, and haemarthrosis, were not systematically evaluated. The influence of infection duration, prior antibiotics, and pathogen characteristics was not systematically established. The study also did not directly resolve the cellular origin of the lipid changes or demonstrate their mechanistic relationship to oxidative stress. Prospective multicentre studies should evaluate a locked model and fixed thresholds in patients undergoing investigation for suspected joint infection. These studies should report uncertainty around diagnostic estimates, assess native and prosthetic joints separately, and determine the incremental value of the lipid score over established markers. Where sample size permits, performance should also be evaluated separately in culture-positive and culture-negative infections. The present findings provide a basis for this next stage of diagnostic development.

## 5. CONCLUSIONS

SF lipidomics identified reproducible infection-associated alterations involving ether-linked phospholipids, selected lysophospholipids, and unsaturated TG. A nine-lipid composite score, developed in the discovery cohort and applied with unchanged thresholds to an independent same-centre validation cohort, showed high discrimination between INF and OA. These findings support further development of a targeted lipid panel as a potential adjunct to standard SF diagnostics. Prospective multicentre validation is needed to establish its incremental diagnostic value, performance in PPI and noninfectious inflammatory conditions, and feasibility in clinical practice.

## Data Availability

The mass spectrometry datasets generated and analysed during the current study are publicly available in the MassIVE repository under accession number MSV000101642 (https://doi.org/10.25345/C57M04D8S). Data have also been deposited in the Zenodo repository (https://doi.org/10.5281/zenodo.23415019), where access to the files is currently restricted. All other data supporting the findings of this study are available within the article and its Supplementary Information.

https://doi.org/10.5281/zenodo.23415019

## Author contributions

MK: Formal analysis, Data curation, Visualization, Writing – original draft, Writing – review and editing.

AK: Investigation, Methodology, Writing – original draft, Writing – review and editing.

DF: Conceptualization, Supervision, Writing – original draft, Writing – review and editing.

MT: Investigation, Writing – review and editing.

EK: Investigation, Writing – original draft, Writing – review and editing.

RB: Formal analysis, Data curation, Visualization, Writing – original draft, Writing – review and editing.

JG: Conceptualization, Supervision, Writing – original draft, Writing – review and editing.

All authors reviewed and approved the final manuscript.

## Ethical Statement

The study protocol was approved by the institutional Ethics Committee as a part of a project funded by the Ministry of Health CR, AZV NW24-10-00395. Informed consent was obtained from all individuals included in this study. The study was conducted in accordance with the Declaration of Helsinki.

## Data and materials availability

The mass spectrometry datasets generated and analysed during the current study are publicly available in the MassIVE repository under accession number MSV000101642 (https://doi.org/10.25345/C57M04D8S). Data have also been deposited in the Zenodo repository (https://doi.org/10.5281/zenodo.23415019). All other data supporting the findings of this study are available within the article and its Supplementary Information.

