## Supplementary Figures for "A Reproducible Synovial Fluid Lipidomic Signature of Infectious Arthritis"

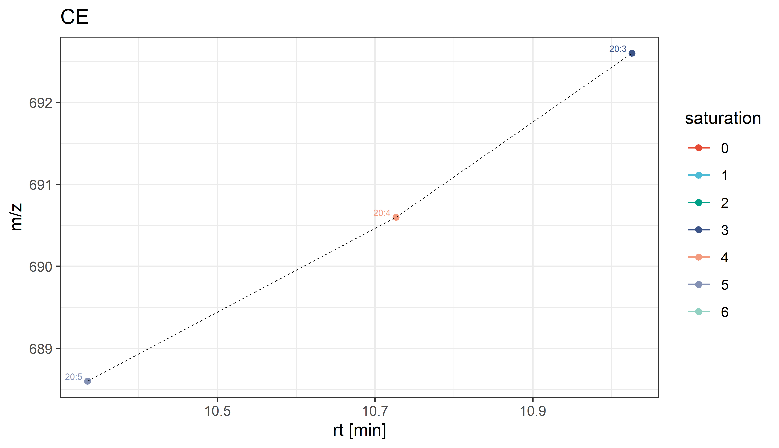

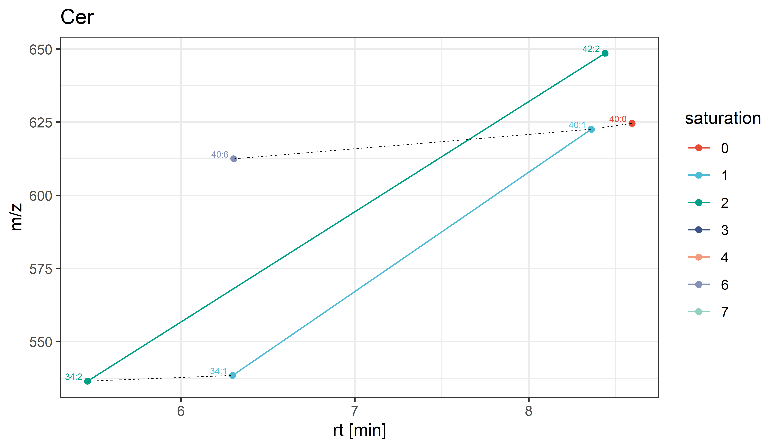

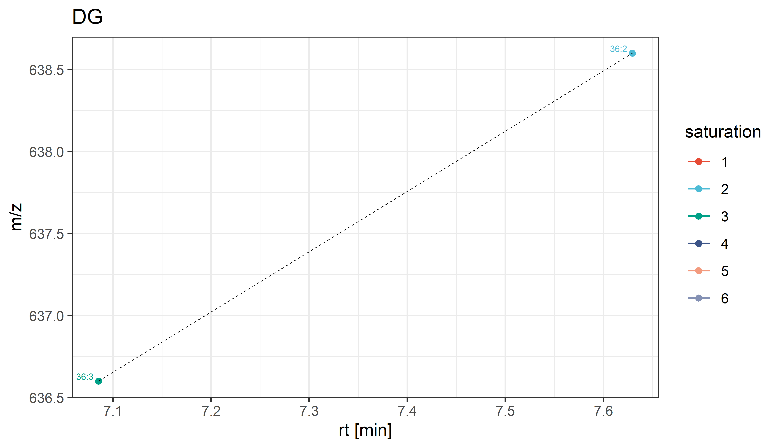

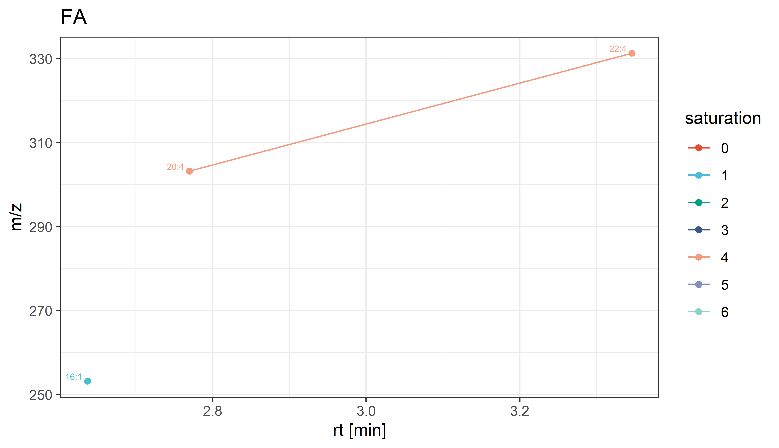

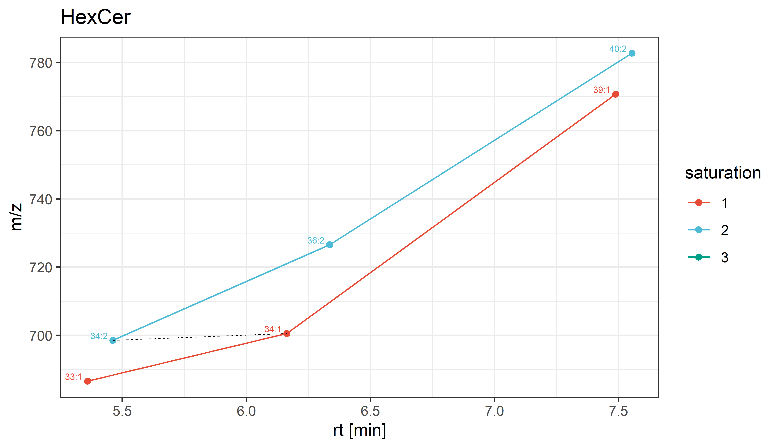

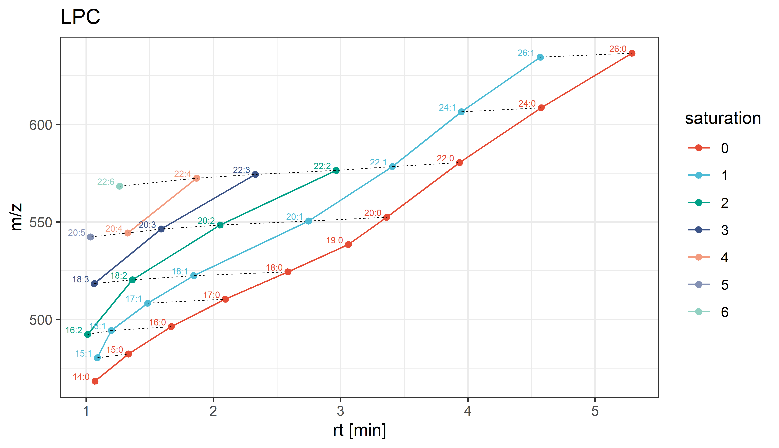

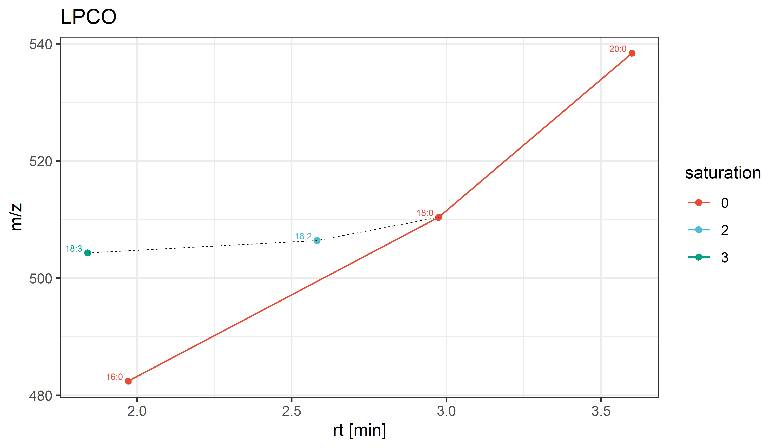

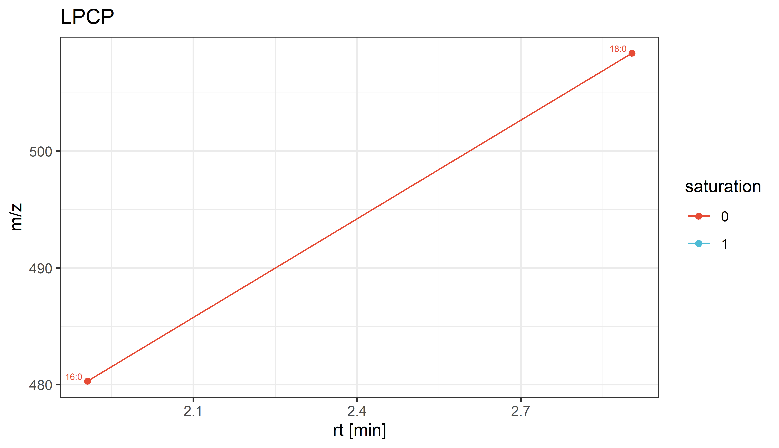

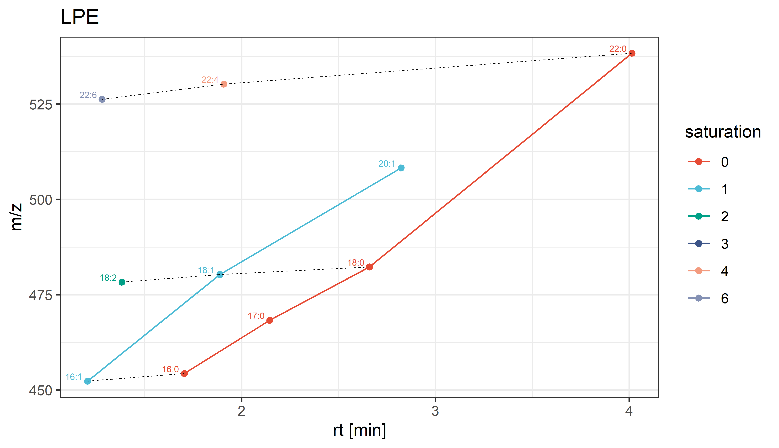

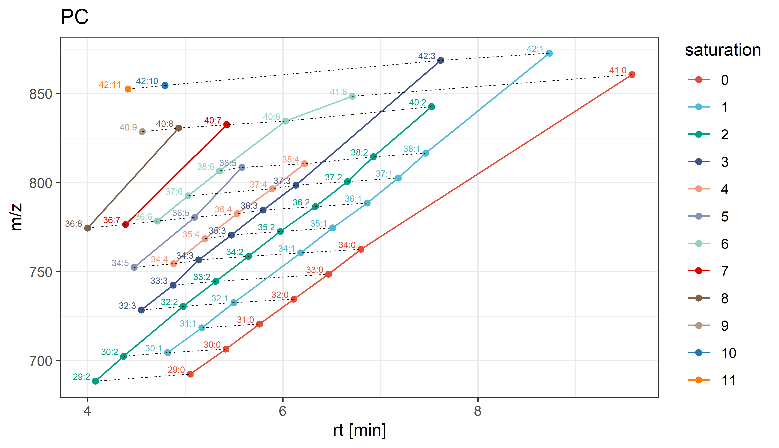

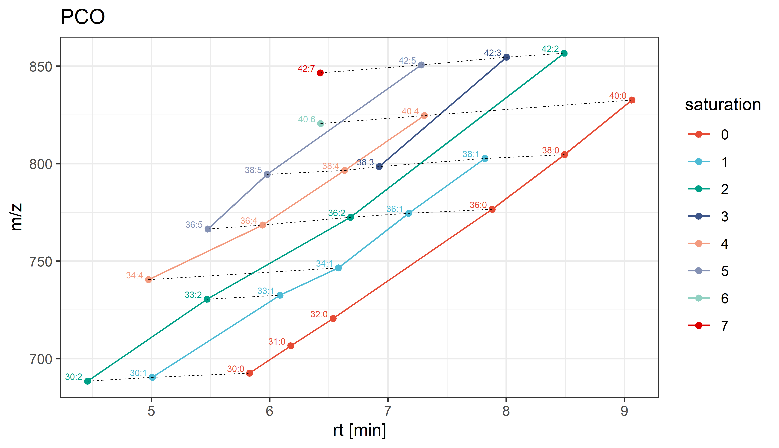

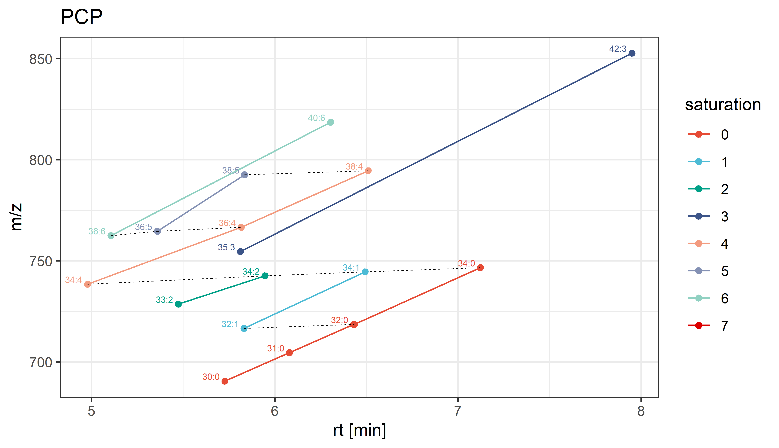

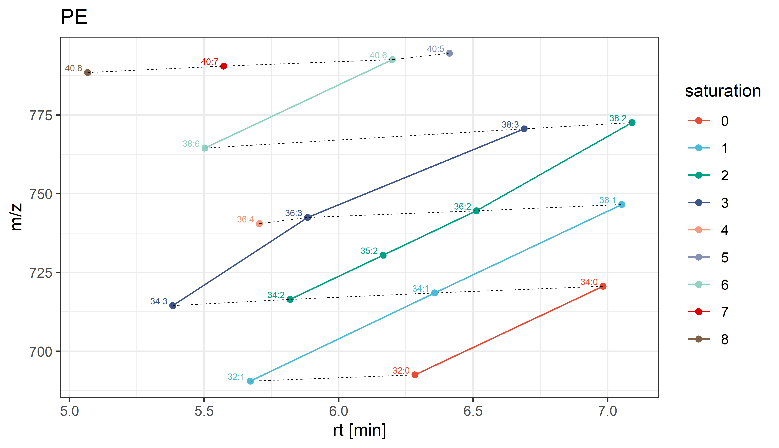

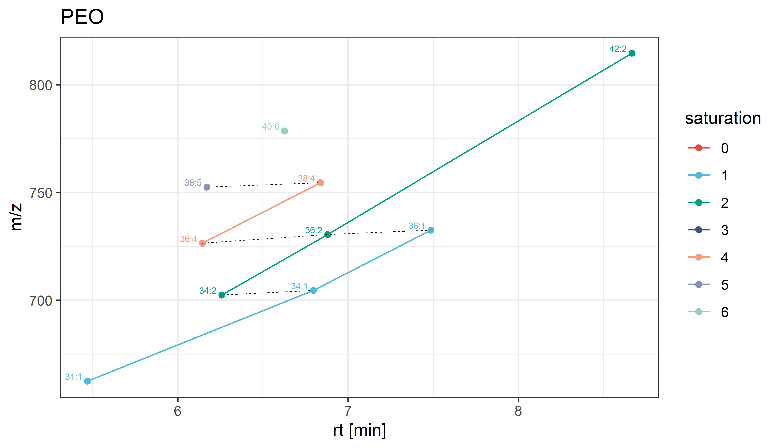

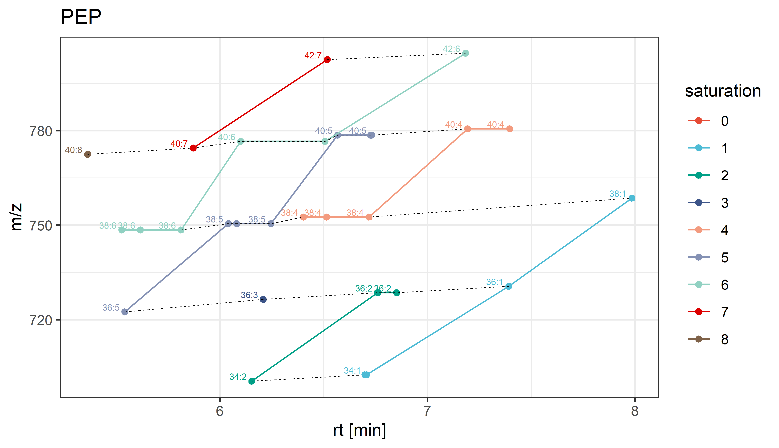

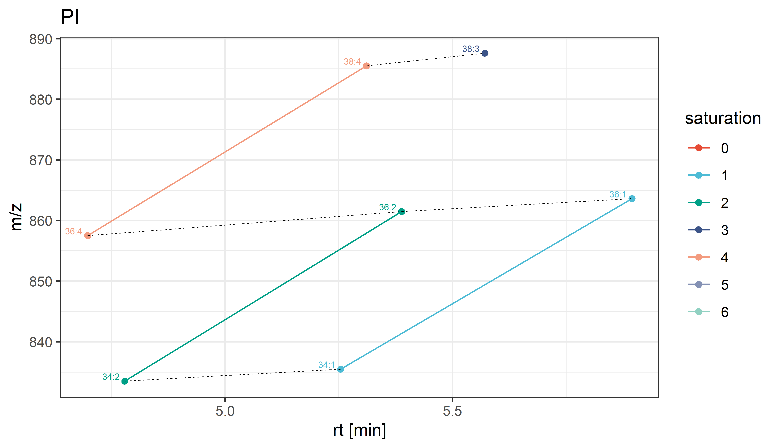

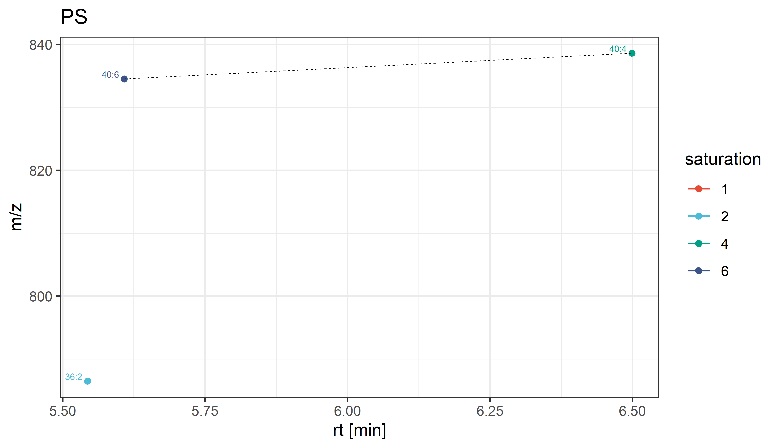

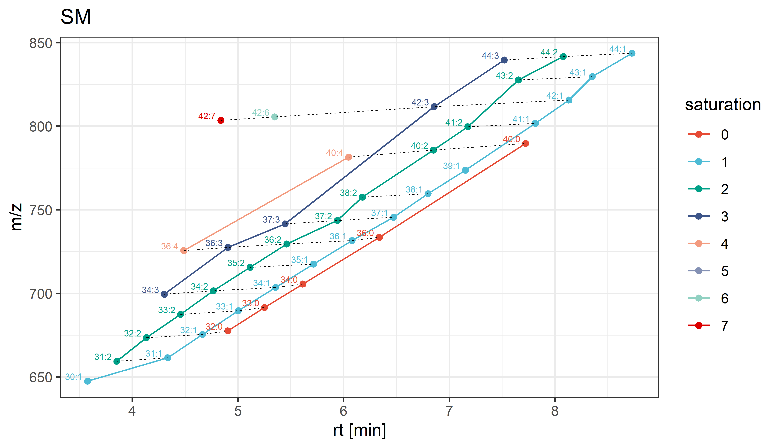

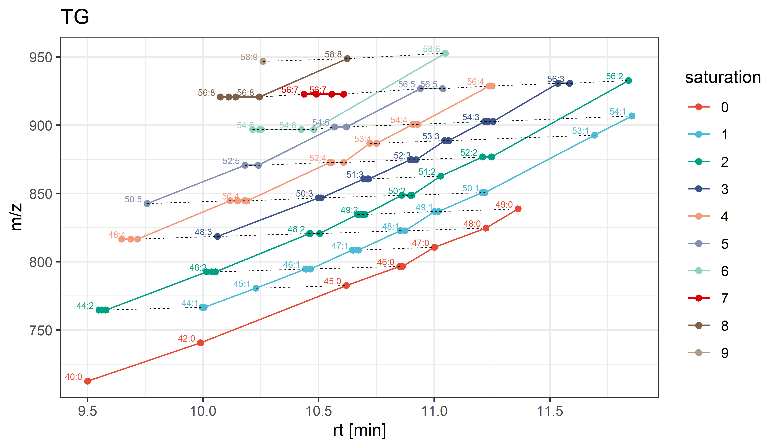

Supplementary Figure 1. Lipid pattern graphs are provided for each lipid class. The x-axis represents retention time in minutes and the y-axis represents the m/z value. Each coloured line connects lipids with the same number of double bonds. Abbreviations: ceramides (Cer), hexosylceramides (HexCer), lysophosphatidylcholines (LPC), lysophosphatidylcholine plasmalogens/plasmanyls (LPC P-/O-), phosphatidylcholines (PC); phosphatidylcholine plasmalogens/plasmanyls (PC P-/O-), lysophosphatidylethanolamines (LPE), lysophosphatidylethanolamine plasmanyls (LPE O-), phosphatidylethanolamines (PE), phosphatidylethanolamine plasmalogens/plasmanyls (PE P-/O-), phosphatidylinositols (PI); phosphatidylserines (PS), sphingomyelins (SM); diacylglycerols (DG), triacylglycerols (TG), cholesteryl esters (CE) and free fatty acids (FA).

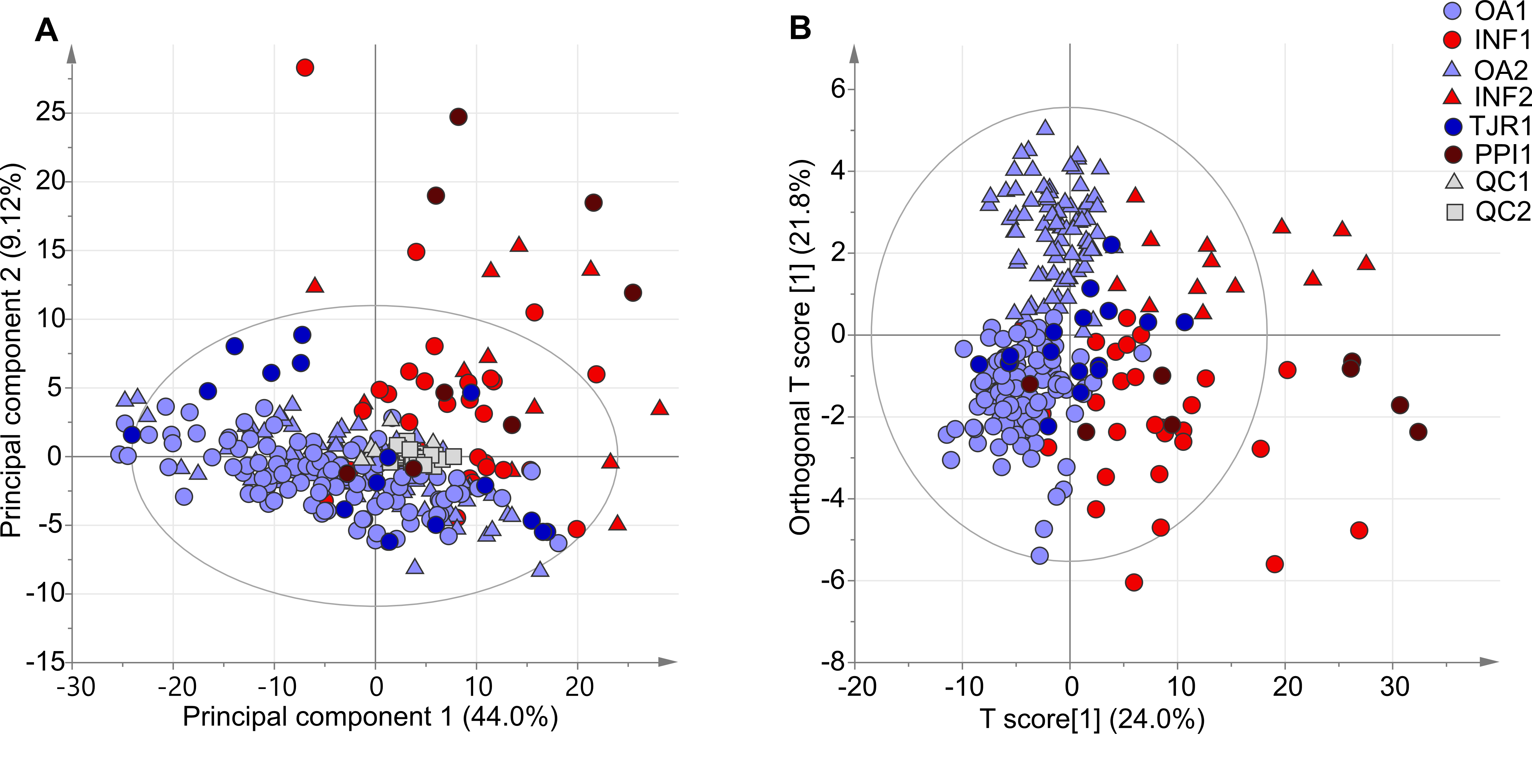

Supplementary Figure 2. Multivariate analysis of the combined discovery and validation cohorts. (A) Unsupervised principal component analysis (PCA) showing the global structure of the dataset across discovery (OA1, INF1, TJR1, PPI1) and validation (OA2, INF2) experiments, with partial separation between infectious and non-infectious groups. Quality control samples (QC1, QC2) cluster tightly, indicating analytical stability. (B) Supervised orthogonal partial least squares discriminant analysis (OPLS-DA).

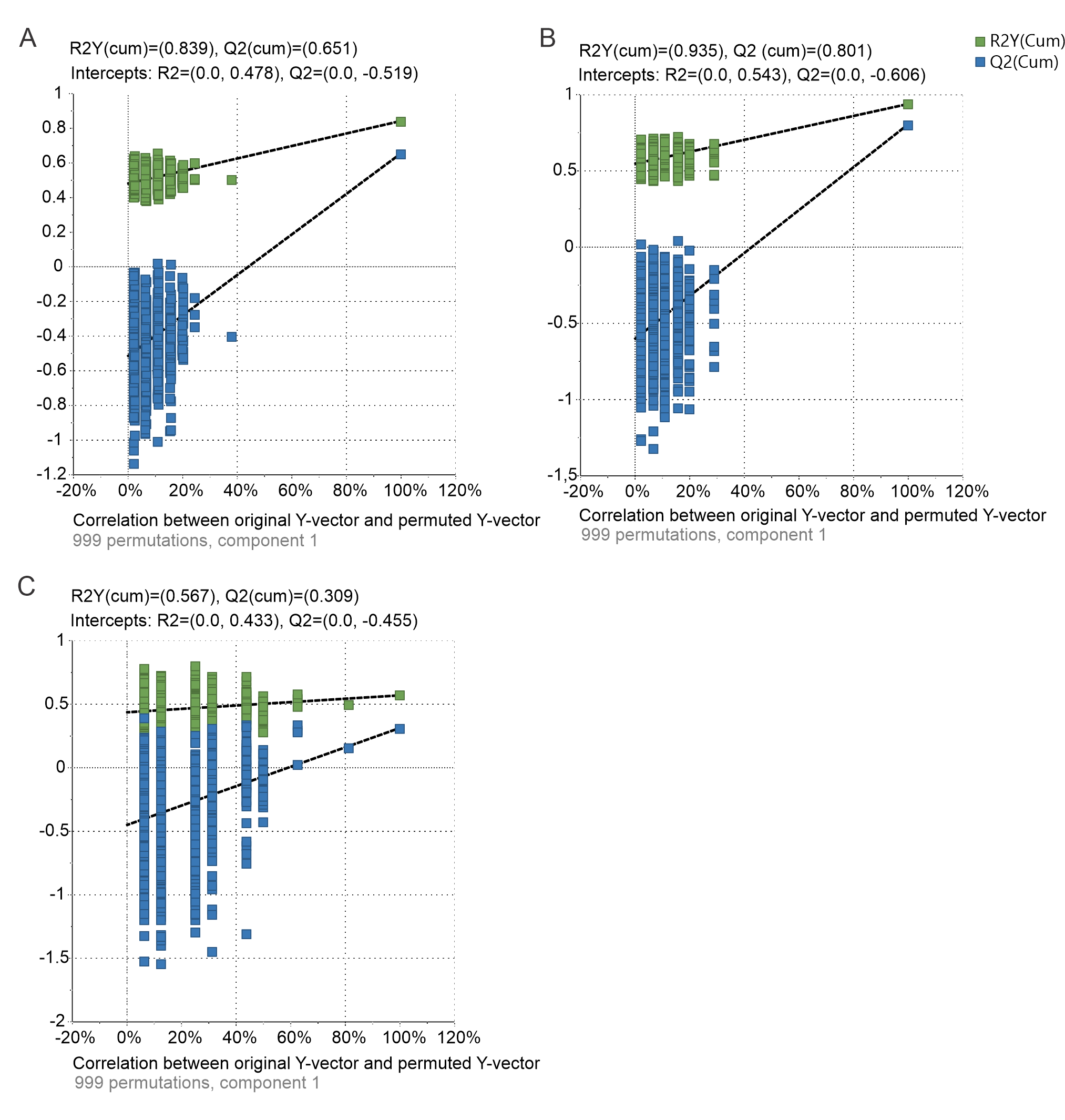

Supplementary Figure 3. Permutation testing (999 permutations) of orthogonal partial least squares discriminant analysis (OPLS-DA) models for (A) INF1-OA1, (B) INF2-OA2 and (C) PPI1-TJR1. Green squares represent cumulative R²Y values and blue squares represent cumulative Q² values.

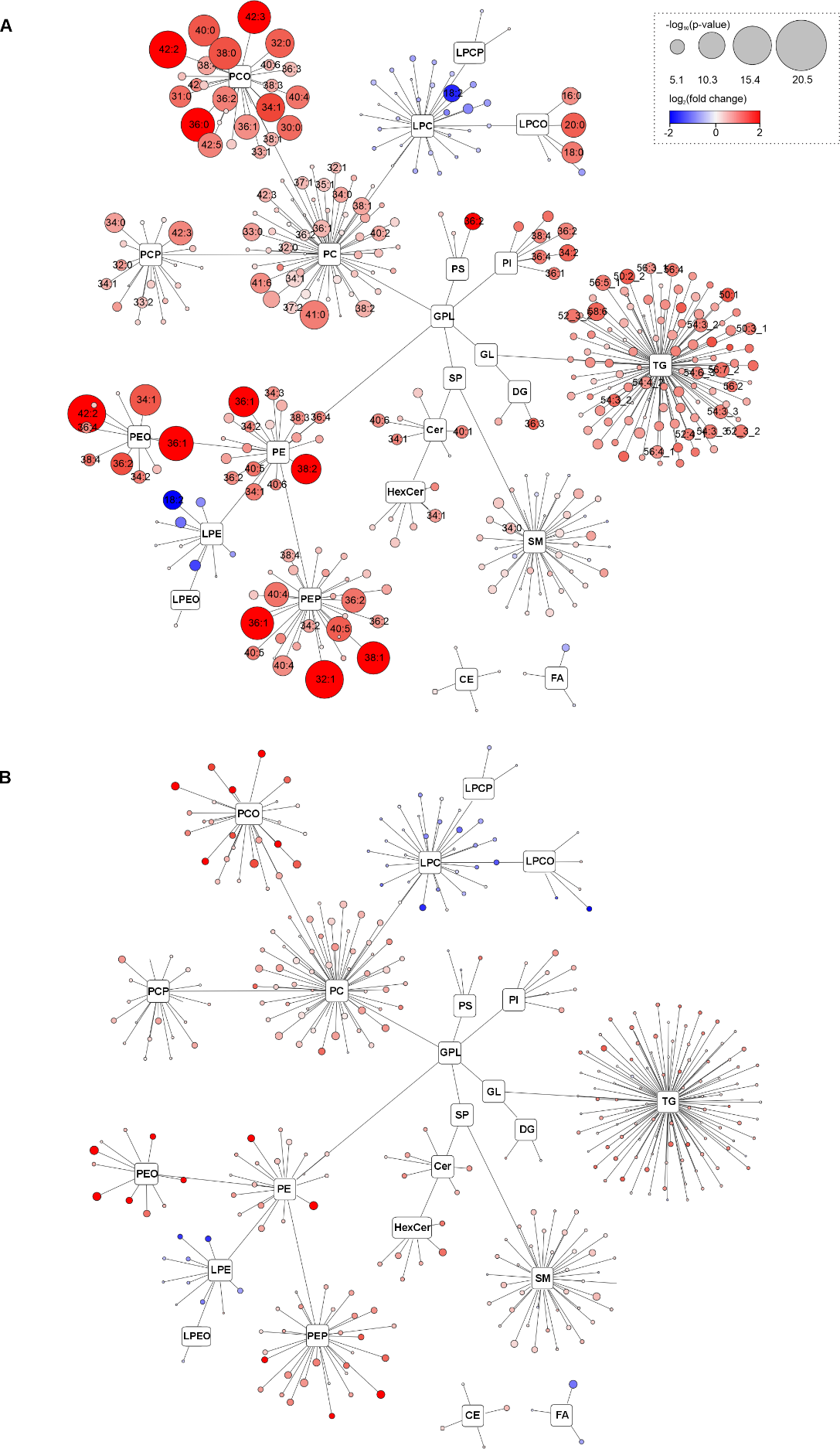

Supplementary Figure 4. Lipid network maps visualising alterations between the (A) INF2 vs. OA2 and (B) PPI1 vs. TJR1 groups, respectively. Node size corresponds to –log₁₀(p-value), and colour indicates log₂(fold change), where red represents increased and blue decreased abundance in infected joint samples compared with noninfected samples. Lipid species showing statistically significant differences according to the Mann–Whitney U test with Bonferroni correction are labelled by name.

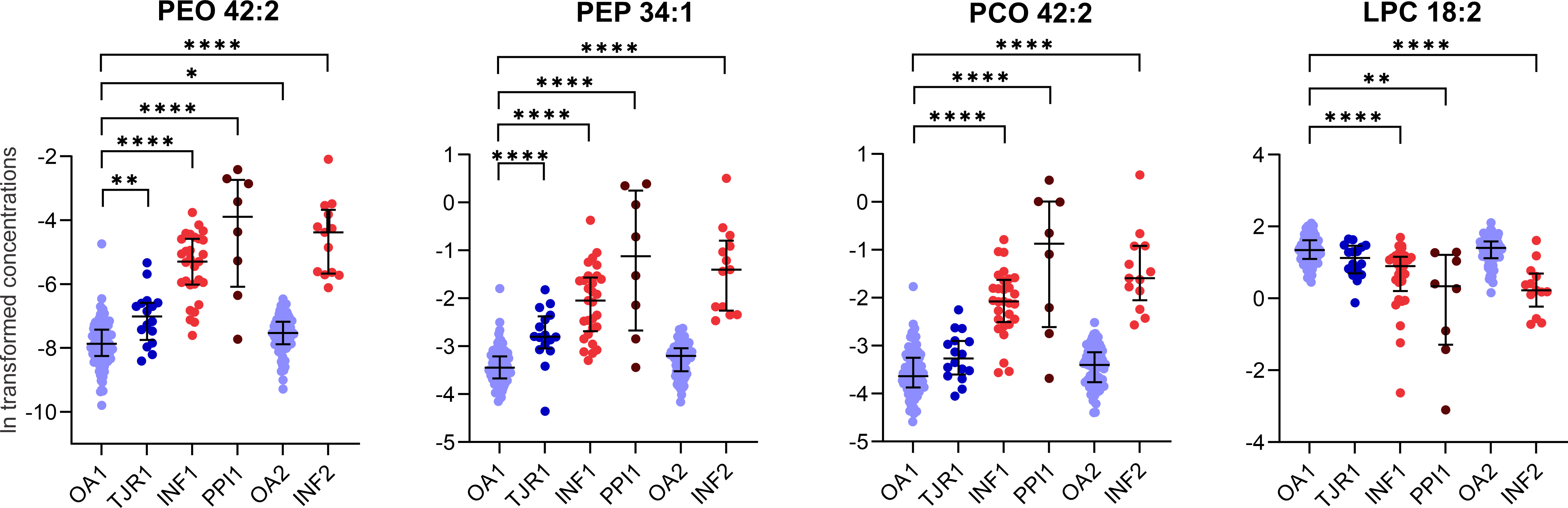

Supplementary Figure 5. Dot plots of representative lipid species identified as discriminative in the discovery phase, showing their abundances in synovial fluid samples from both the discovery and validation cohorts. Statistical differences between groups in the discovery (OA1, INF1, TJR1, PPI1) and validation (OA2, INF2) experiments were evaluated using the Kruskal–Wallis test followed by Dunn’s multiple comparisons test. Multiplicity-adjusted p-values are reported only for lipid species exhibiting statistically significant differences relative to OA1 (*p < 0.05, **p < 0.01, ***p < 0.001, ****p < 0.0001).

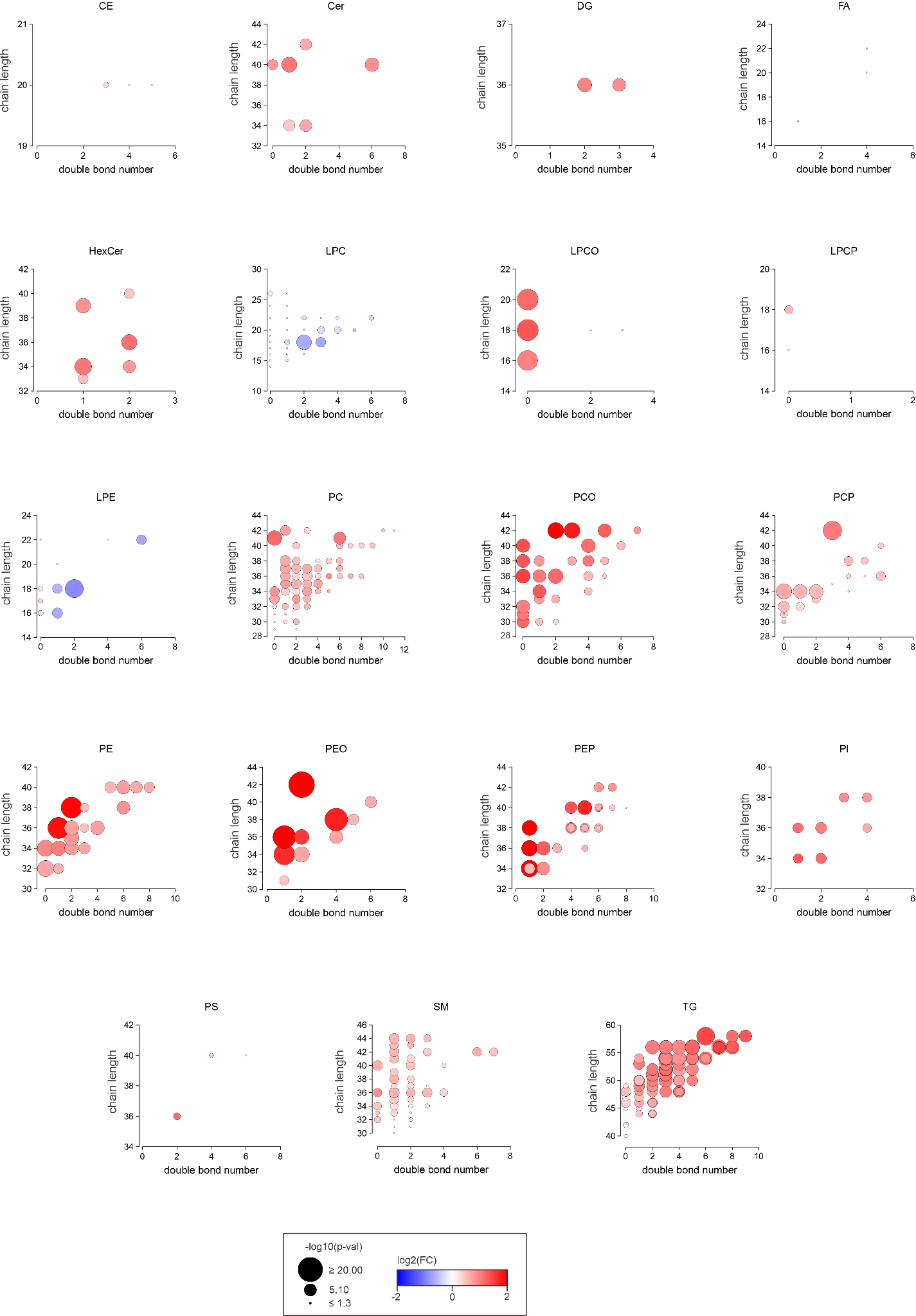

Supplementary Figure 6. Lipid class–specific distribution of lipid species plotted according to fatty-acyl chain length and double-bond number. Bubble size represents −log_10_(p-value), and colour indicates log₂(fold change) (red = increased in INF1 compared with OA1; blue = decreased in INF1).

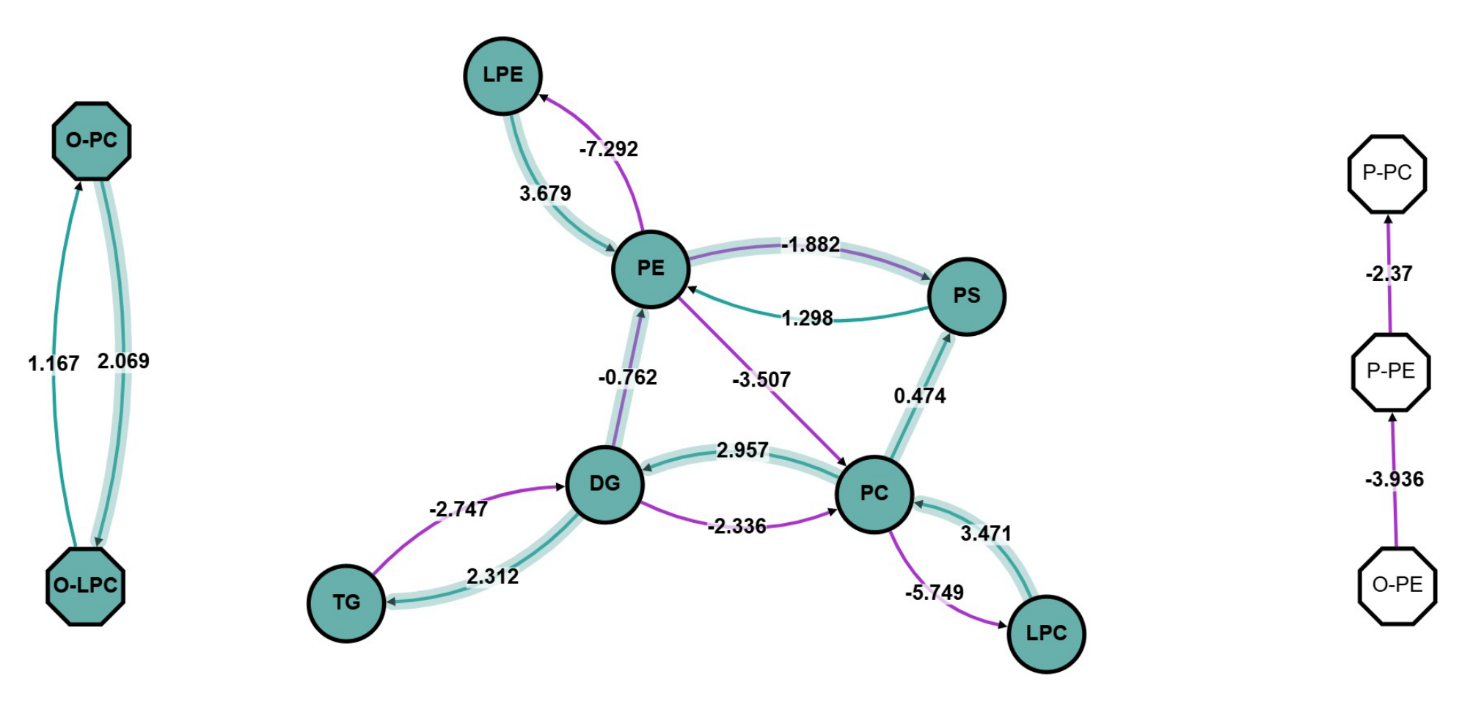

Supplementary Figure 7. Pathway-oriented interpretation of infection-associated lipid remodelling in synovial fluid. BioPAN analysis visualising directionally consistent transitions between lipid classes based on Z-score changes (INF1 vs OA1). Node colours indicate relative enrichment or depletion, while edge direction reflects coordinated shifts consistent with phospholipid remodelling pathways. The analysis does not infer absolute enzyme activities but highlights pathway-level coherence of observed lipidomic alterations.

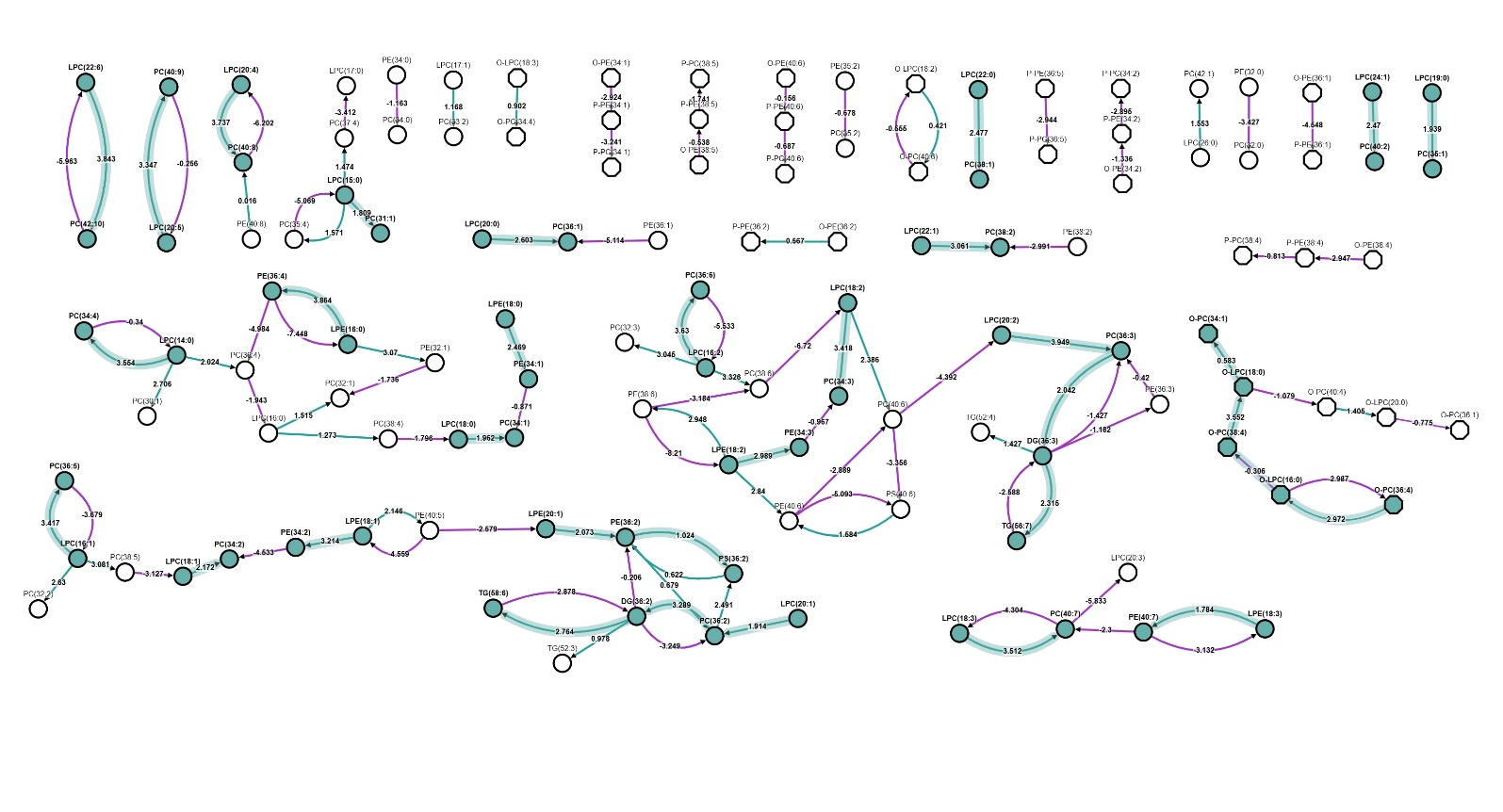

Supplementary Figure 8. Detailed BioPAN network of directionally altered lipid reaction chains (INF1 vs OA1). Comprehensive BioPAN visualisation of lipid subclass transitions identified as directionally altered between infectious arthritis (INF1) and osteoarthritis (OA1). Nodes represent individual lipid molecular species, and edges indicate substrate–product relationships within annotated phospholipid remodelling pathways. Edge-associated z-scores quantify the direction and magnitude of coordinated changes between lipid pairs. Teal edges denote transitions enriched in INF relative to OA, whereas purple edges indicate suppressed transitions. Node colouring reflects relative abundance changes.

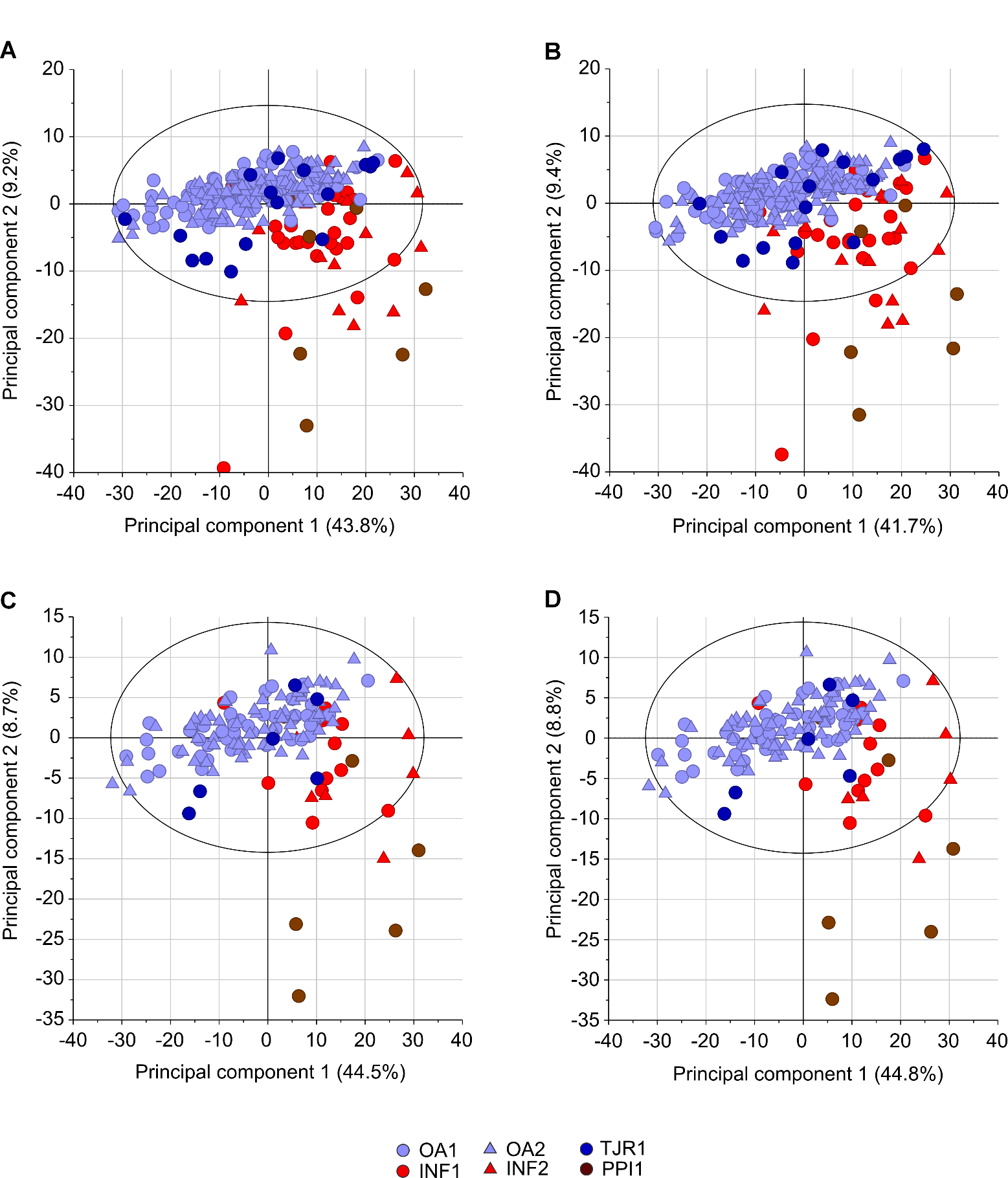

Supplementary Figure 9. Principal component analysis of synovial fluid lipidomic profiles before and after adjustment for patient characteristics. PCA score plots following separate adjustment for (A) sex and (B) age (n = 250). For BMI, PCA was performed on the subset of patients with available data (n = 143), (C) before and (D) after adjustment. Covariate adjustment was performed using lipid-wise ordinary least squares regression models, with diagnostic group included as a categorical covariate.

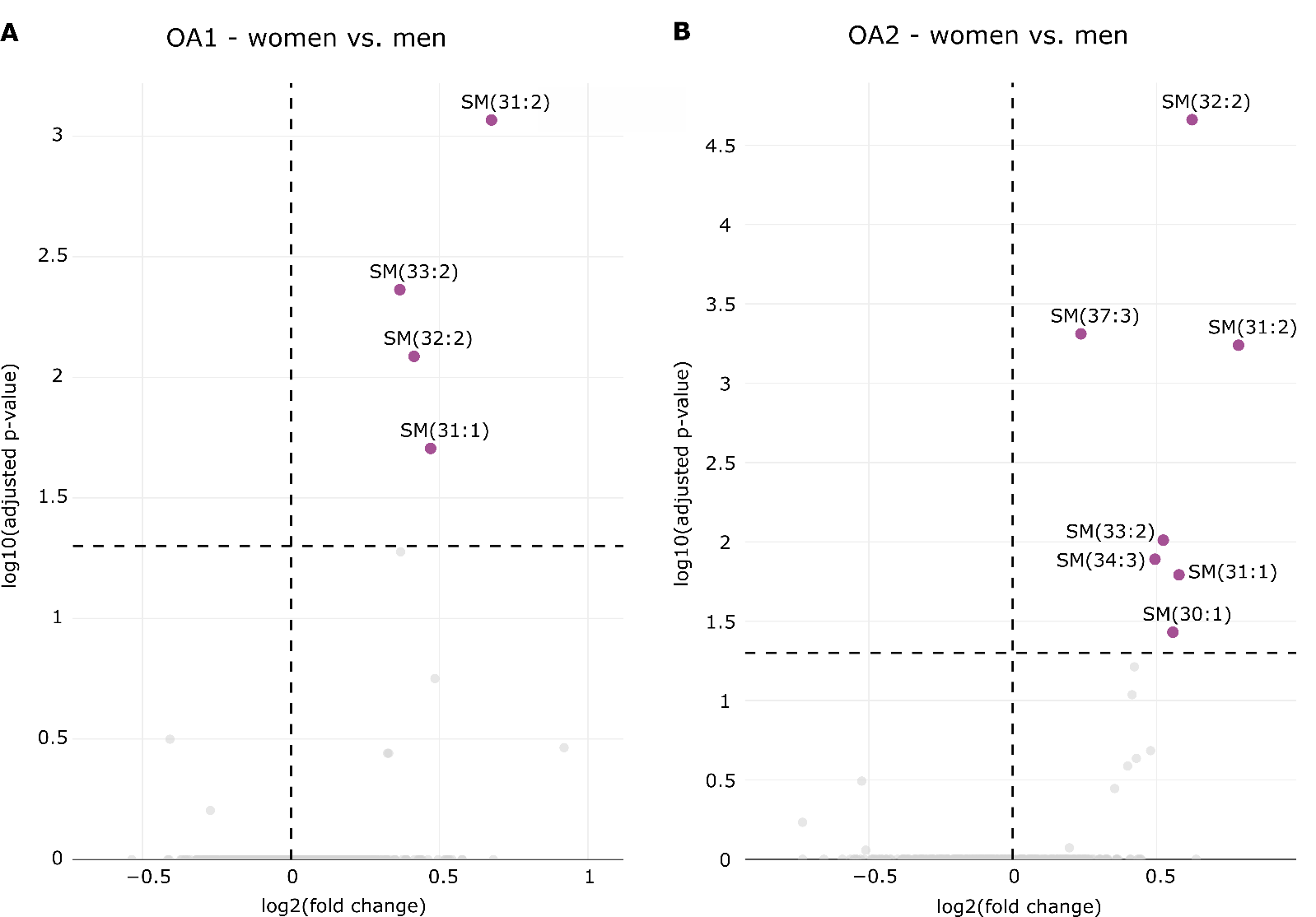

Supplementary Figure 10. Sex-associated differences in synovial fluid lipid profiles in osteoarthritis. Volcano plots comparing lipid abundances between female and male patients in (A) the discovery cohort (OA1) and (B) the validation cohort (OA2). Statistical significance was assessed using the Mann–Whitney U test with Bonferroni correction for multiple testing. Purple points indicate statistically significant lipids (adjusted p < 0.05), whereas grey points represent non-significant lipids. Positive log_2_(fold change) values indicate higher lipid abundances in female patients. Dashed lines indicate the significance threshold (adjusted p = 0.05) and log_2_(fold change) = 0.
